# Visceral adipose tissue rather than total body fat percentage adds to anthropometry in concurrent cardiometabolic risk stratification: NHANES 2015–2018 with temporal validation

**DOI:** 10.64898/2026.12.21.26371188

**Authors:** Xiaonan Zhan, Majun Shen, Yichi Zhang, Xingwei Mao

## Abstract

**Background:** Visceral adipose tissue (VAT) and body fat percentage (BF%) from dual-energy X-ray absorptiometry (DXA) relate to cardiometabolic risk, but which of them adds information beyond anthropometry is unclear. In our earlier NHANES 2011–2014 analysis, DXA adiposity added a reproducible increment, but VAT and BF% were entered together.

**Methods:** We studied adults aged 40–59 years in NHANES 2015–2016 (development, n=562) and 2017–2018 (temporal validation, n=428). The outcome was at least two of elevated blood pressure, fasting glucose or triglycerides, or low HDL cholesterol. To age, sex, BMI and waist circumference (F0) we added BF% (F1a), VAT (F1b) or both (F1c). Logistic regression was primary; elastic-net and XGBoost were supportive. Development used nested cross-validation; frozen models were scored once in validation. Paired increments used 2000 stratified bootstrap resamples.

**Results:** The outcome occurred in 316 (56.2%) and 234 (54.7%) participants. Adding VAT increased the logistic regression AUC by 0.0296 (95% CI 0.0088–0.0502) in development and 0.0425 (0.0185–0.0667) in validation, and adding both measures by 0.0427 (0.0178–0.0692) and 0.0569 (0.0276–0.0882), whereas BF% alone did not improve it. The AUC increment of BF% beyond VAT was uncertain (validation 0.0144 [−0.0047 to 0.0345]), although post hoc IDI and continuous NRI were positive. VAT increments were consistent across algorithms and in survey-weighted analyses, and calibration was acceptable. Given VAT and anthropometry, BF% had a negative coefficient in every cross-validation fold.

**Conclusions:** In middle-aged adults, DXA-measured VAT, rather than total body fat percentage, added reproducible information to anthropometry for concurrent cardiometabolic risk stratification.

## 1. Introduction

Cardiometabolic abnormalities, including elevated blood pressure, dysglycaemia, hypertriglyceridaemia and low high-density lipoprotein (HDL) cholesterol, tend to occur together and account for much of the burden of type 2 diabetes and cardiovascular disease [1]. Body mass index (BMI) and waist circumference are the usual clinical measures of excess adiposity, but neither shows where fat is stored. In the Framingham Heart Study, visceral adipose tissue (VAT) was more strongly associated with metabolic risk factors than subcutaneous fat and remained associated with them after adjustment for BMI and waist circumference [2]. VAT has also been associated with incident prediabetes and diabetes [3] and with incident metabolic syndrome across categories of BMI [4], and it is regarded as an independent marker of cardiometabolic risk [5]. Total body fat, by contrast, measures how much fat a person carries but not where it is; for a given fat mass, risk varies with the balance between visceral and lower-body subcutaneous stores [6,7].

Dual-energy X-ray absorptiometry (DXA), which also measures whole-body fat percentage, can estimate VAT with close agreement with computed tomography [8], and DXA-derived VAT is available for large population samples such as the National Health and Nutrition Examination Survey (NHANES) [9]. In NHANES, VAT discriminated the metabolic syndrome well on its own, although waist circumference performed similarly in several comparisons [10]. Such single-marker comparisons do not show whether a measure adds information to a model that already contains BMI and waist circumference [11], and even established risk factors often change the area under the receiver operating characteristic curve (AUC) only modestly [12]. The relevant questions are therefore whether VAT, body fat percentage (BF%) or both improve stratification beyond anthropometry, and whether any gain is reproducible in a later sample.

This study follows an earlier analysis of the two preceding NHANES cycles [13]. That analysis was designed to test whether handgrip strength improves stratification of the same outcome beyond detailed body composition, and it added measures in a prespecified sequence to a logistic regression model containing age, sex, BMI and waist circumference. Adding DXA BF% and VAT together was the only step with a reproducible increment: the AUC increased by 0.0209 (95% CI 0.0024–0.0402) in the 2011–2012 development cohort (n=508) and by 0.0209 (0.0032–0.0375) in the 2013–2014 temporal validation cohort (n=616), whereas appendicular lean mass and grip strength added no further discrimination. Because the two DXA measures were entered together, that analysis could not show which of them carried the information.

We therefore examined the adiposity signal in the next two NHANES cycles, 2015–2016 and 2017–2018, which do not overlap with the earlier samples, using the same outcome definition and the same baseline predictors. We asked whether BF%, VAT or both improve discrimination, overall accuracy and calibration beyond age, sex, BMI and waist circumference. The aim was not to evaluate DXA as a screening test for these abnormalities, which are established directly and at lower cost by blood pressure measurement and fasting blood tests, but to identify which DXA adiposity measure carries information that anthropometry does not. Models were developed under leakage controls with nested cross-validation, compared in pairs on the same participants, and scored once, after freezing, in a temporally separated validation cohort. We also examined decision curves, survey-weighted estimates and cross-fitted explanations of how the models used the two DXA measures.

## 2. Methods

### 2.1. Study design and data source

NHANES is a continuous cross-sectional survey of the civilian, non-institutionalised US population. It uses a complex, multistage probability design and combines household interviews with standardised examinations and laboratory tests in mobile examination centres [14]. We used the 2015–2016 cycle for model development and the 2017–2018 cycle as a temporally separated validation cohort. Because predictors and outcome were measured at the same visit, the models address concurrent risk stratification (phenotype classification) rather than prediction of future events. The analysis specification (outcome, eligibility, predictor sets, algorithms, cross-validation scheme, model-selection rule, comparisons and bootstrap settings) was fixed in the analysis code before the development data were analysed, and it was stored together with SHA-256 checksums of all fitted pipelines before the 2017–2018 data were read. The specification described the study as exploratory; the study was not registered. Reporting follows the TRIPOD+AI statement [15] (Supplementary Table S8).

### 2.2. Participants

In each cycle we included participants aged 40–59 years. This range was prespecified and is the same as in the earlier analysis [13], in which it was chosen for comparability with a previous study of physical fitness and the metabolic syndrome in middle-aged adults [16], an age group in which the metabolic syndrome is already common [17]; the upper limit is also the upper age limit of the NHANES whole-body DXA examination (8–59 years) [9]. We excluded participants with recorded pregnancy at the examination (pregnant participants were also ineligible for DXA) and required height, BMI and waist circumference within plausibility ranges; a completed whole-body DXA scan with a valid android/gynoid region and non-missing fat measures; complete outcome measurements (blood pressure, fasting glucose, triglycerides and HDL cholesterol); a positive fasting-subsample weight; and a recorded fasting time of 8–24 h (Fig. 1A). The same rules were applied to both cycles. In the validation cycle, the fasting-time rule excluded 19 participants whose fasting time was not recorded although they had a positive fasting-subsample weight; no development participant was excluded at this step. Variable definitions are given in Supplementary Methods S1.

**Fig. 1.**
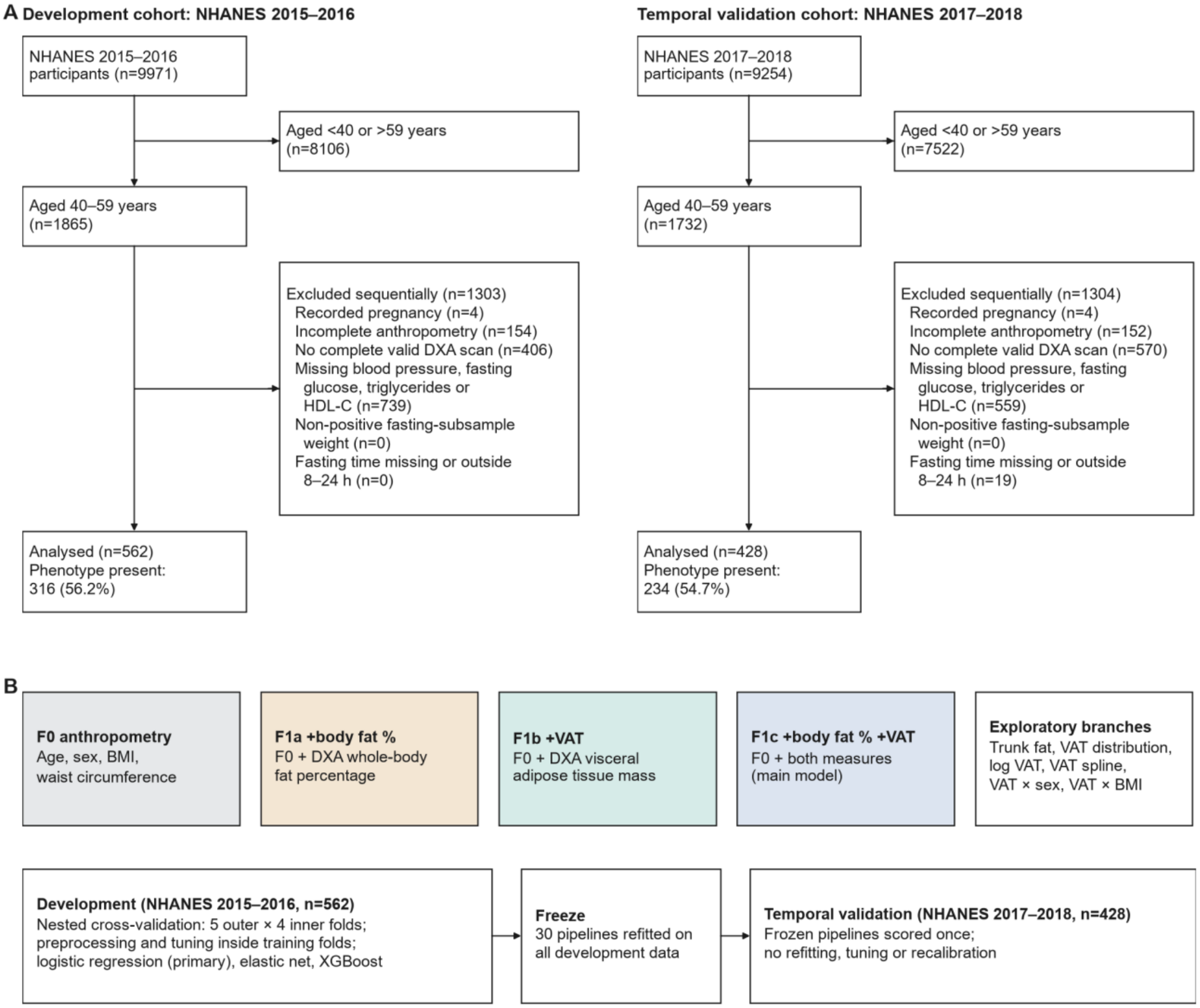
Participant flow and study design. (A) Participant flow in the development (NHANES 2015–2016) and temporal validation (NHANES 2017–2018) cohorts; exclusions after the second box were applied sequentially in the order listed. In the validation cohort, 19 participants with a positive fasting-subsample weight but no recorded fasting time were excluded at the last step; no development participant was excluded at this step. (B) Feature sets and development–validation workflow. F0 contains age, sex, BMI and waist circumference; F1a, F1b and F1c add DXA body fat percentage, VAT mass or both; six exploratory branches were evaluated alongside them. Shading in panel B matches the colours of the models in the other figures and has no statistical meaning. DXA=dual-energy X-ray absorptiometry. VAT=visceral adipose tissue.

### 2.3. Outcome

The outcome, referred to here as high cardiometabolic risk, was a clustering of cardiometabolic abnormalities, defined as at least two of the following four: systolic blood pressure ≥130 mmHg, diastolic blood pressure ≥85 mmHg or current antihypertensive medication; fasting glucose ≥100 mg/dL, diagnosed diabetes or use of insulin or glucose-lowering pills; triglycerides ≥150 mg/dL; and HDL cholesterol <40 mg/dL in men or <50 mg/dL in women (lipid-lowering treatment was not counted). This outcome is not the metabolic syndrome, which under the harmonised criteria requires three of five components, one of them an elevated waist circumference [1]; we used only the cut-points of the other four components. Waist circumference was left out of the outcome because it was a predictor, and an outcome that contains one of the predictors would overstate model performance. We required two abnormalities for two reasons. First, two is the number of these four abnormalities that the International Diabetes Federation definition of the metabolic syndrome requires in addition to central obesity [18], and under the harmonised criteria it is the number that a person with an elevated waist circumference needs for the diagnosis. Second, the presence of two or more cardiometabolic abnormalities, none of them waist circumference, has been used in NHANES to define the clustering of cardiometabolic risk factors [19]. Blood pressure was the mean of the second to fourth readings when available and otherwise the mean of all readings. Questionnaire items counted only when answered “yes”. The definition was the same as in the earlier analysis [13].

### 2.4. Predictors and feature sets

Predictors entered the models only through a fixed whitelist. The baseline set F0 contained age, sex, BMI and waist circumference. F1a added DXA whole-body fat percentage (BF%) [20], F1b added VAT mass and F1c added both. VAT mass (g) is estimated by the Hologic APEX software as the fat inside the abdominal cavity at approximately the L4–L5 interspace [9,21]. Six further branches, each added to F0, were prespecified as exploratory: trunk fat mass (F1d); a distribution set with VAT residualised on BMI and the trunk-to-total fat ratio (F2); log-transformed VAT; a restricted cubic spline of VAT with knots at the 5th, 35th, 65th and 95th percentiles; and VAT-by-sex and VAT-by-BMI interactions. Outcome components, blood pressure and laboratory values, diagnoses, medication use, race and ethnicity, survey design variables and identifiers never entered a model. DXA measures of abdominal subcutaneous and gynoid fat were available but were not among the prespecified predictors; they were used only in a post hoc descriptive analysis. Waist-to-height ratio, an inexpensive anthropometric index proposed for cardiometabolic screening [22], was likewise not among the prespecified predictors; it was examined in a post hoc sensitivity analysis (Section 2.9).

### 2.5. Model development

Three algorithms were fitted for every feature set: L2-penalised logistic regression, prespecified as the algorithm for the primary comparisons; elastic-net logistic regression [23]; and gradient-boosted trees (XGBoost) [24]. Each pipeline comprised training-fold median imputation, construction of derived features (such as the BMI residualisation and spline knots), standardisation and the classifier, so that no information from held-out participants entered preprocessing [25]; the analysed samples had no missing predictor values. Development performance was estimated by nested cross-validation with five stratified outer folds and four stratified inner folds [26]. All 30 configurations (ten feature sets by three algorithms) shared the same outer folds (seed 20260913), and each participant received one out-of-fold (OOF) prediction per configuration. Hyperparameters were tuned in the inner folds by AUC: the inverse regularisation strength C (0.01, 0.1, 1, 10 or 100) for logistic regression; C and the L1 ratio (0.1, 0.5 or 0.9) for elastic-net; and eight random draws from a fixed grid for XGBoost (Supplementary Table S7). After the development analyses, each pipeline was refitted on all 562 development participants, with hyperparameters chosen by four-fold cross-validation, and saved with its checksum. No fit produced a convergence warning. Because the outcome prevalence was close to 50%, no class-imbalance methods were used.

### 2.6. Model selection, temporal validation and data-access history

The prespecified selection rule designated the configuration with the highest pooled OOF AUC as the final model, and the primary incremental comparisons were prespecified within logistic regression. At download (9 September 2026), the 2017–2018 files were stored as a separate archive with a lock record that prohibited parsing, counting or inspecting them before the final scoring run. After all development analyses and final fits were complete, the frozen pipelines were applied once to the 2017–2018 cohort, without refitting, tuning, threshold selection or recalibration. The rule selected elastic-net F1c (OOF AUC 0.7683); logistic regression F1c ranked second (0.7680). After the validation results were available, we designated logistic regression F1c as the main reported model, so that the model, the primary increments and the explanations refer to the same algorithm; elastic-net F1c is reported alongside it. The lock was procedural rather than a file-system access control, and its record was not updated after the scoring run, so first access to the validation files at that run is documented in the project records but cannot be independently verified. For these reasons, and because the main model was designated after validation scoring, we describe 2017–2018 as a temporally separated validation cohort rather than an untouched test set. Later descriptive, weighted, subgroup and explanation analyses used the exported cohort and prediction files, and none of the 30 frozen models was refitted or changed; a post hoc sensitivity analysis fitted three additional models (Section 2.9; Supplementary Methods S2).

### 2.7. Performance evaluation

Discrimination was assessed with the AUC (primary metric) and average precision, and overall accuracy with the Brier score and log loss. Calibration was summarised by calibration-in-the-large (CITL; the intercept with the slope fixed at 1), the calibration slope and calibration curves over ten equal-size groups [27]; intervals for CITL and slope used the observed-information Wald method. Decision curves were evaluated over thresholds of 0.05–0.80 in steps of 0.01, the range fixed in the evaluation code [28]. Increments were calculated as the extended minus the reference model; changes in the Brier score are reported as reductions, so that positive values indicate improvement. Uncertainty was quantified with 2000 outcome-stratified participant bootstrap resamples of the fixed predictions (seed 20260913), using the same resampled participants for both models in a comparison, and percentile 95% confidence intervals (CIs). The four primary comparisons were F1a, F1b and F1c versus F0, and F1c versus F1b, within logistic regression; comparisons with the other algorithms and branches were supportive or exploratory. No adjustment was made for multiplicity. CITL and the incremental net benefit with its bootstrap interval were computed for this report from the archived predictions and were not part of the original evaluation output. After validation scoring, we also computed the integrated discrimination improvement (IDI) and the continuous net reclassification improvement (NRI) [29,30], together with the categorical NRI at a threshold of 0.50, for the same comparisons and with the same bootstrap resamples; these measures were not prespecified, and NRI is reported separately for participants with and without the outcome [31]. Also after validation scoring, we computed sensitivity, specificity and positive and negative predictive values at the same threshold of 0.50 for the four logistic models, with paired differences between models from the same bootstrap resamples. This threshold is the one used for the confusion matrices saved by the training code; it was not chosen from the results.

### 2.8. Model explanation

To describe how the main model used its predictors, we computed cross-fitted contributions for logistic regression F1c in the development cohort. Each participant’s contributions came from the outer-fold model that had not been trained on that participant and were the products of that fold’s standardised coefficients and the participant’s standardised predictor values, on the log-odds scale. Together with the fold intercept, the contributions reproduced the OOF predictions (maximum within-fold range of reconstructed intercepts 2.8×10⁻¹⁴). Coefficient stability was examined across the five outer folds. These contributions describe model behaviour; they are not Shapley values and do not represent incremental value or causal effects.

### 2.9. Descriptive statistics, survey-weighted sensitivity analysis and subgroups

Cohort characteristics are reported as unweighted mean (SD), median (interquartile range) or n (%), with standardised mean differences (SMDs) [32]. Because NHANES oversamples some population groups, the primary analyses describe performance in the analysed samples rather than in the US population. In a sensitivity analysis, AUCs, Brier scores and paired increments were re-estimated with the fasting-subsample weights, masked variance strata and pseudo-primary sampling units (PSUs) [14,33]. CIs were obtained with a Rao–Wu rescaling bootstrap applied to the fixed predictions (2000 replicates, seed 20260922; in each stratum with n PSUs, n−1 were drawn with replacement and the weights rescaled) [34], and Taylor-linearisation standard errors were computed as a check [35]. An earlier supplementary analysis of this archive had resampled all n PSUs per stratum without rescaling, which underestimates the variance by about half when each stratum has two PSUs; we report the corrected intervals. Performance within NHANES race and ethnicity groups was described with participant bootstrap intervals; formal interaction analyses were listed as not executed in the analysis specification and were not performed. In a post hoc descriptive analysis added after validation scoring, we compared DXA abdominal subcutaneous fat mass (fat outside the abdominal cavity at approximately the L4–L5 interspace), gynoid fat mass, the ratio of VAT to abdominal subcutaneous fat and the android-to-gynoid fat ratio between participants with and without the outcome, overall and within sex [9,21]; these measures did not enter any model. In a post hoc sensitivity analysis, also added after validation scoring, we examined whether an inexpensive anthropometric index could account for the VAT increment. Waist-to-height ratio (waist circumference divided by height) was added to F0, and VAT, or VAT and BF%, were then added to this extended baseline. The three additional logistic regression pipelines used the same code, hyperparameter grid, cross-validation folds and seeds as the frozen ones; they were fitted in the development cohort and scored once in the validation cohort. With the same scikit-learn version, refitting three of the frozen logistic pipelines with this code reproduced their archived predictions to within 10⁻¹⁴.

### 2.10. Software and ethics

Models were fitted with Python 3.12.14, scikit-learn 1.8.0 and XGBoost 3.4.1. All reported metrics were recomputed from the archived predictions with independent code; the recomputed AUCs, bootstrap intervals, paired increments and decision curves matched the archived values to within 10⁻¹⁵ (XGBoost Brier scores to within 10⁻⁷, because its probabilities were stored in single precision). Figures were produced with matplotlib to Elsevier artwork specifications. The NHANES protocols were approved by the National Center for Health Statistics Ethics Review Board (2015–2016: continuation of Protocol #2011-17; 2017–2018: Protocol #2018-01 from 26 October 2017, preceded by continuation of Protocol #2011-17), and all participants provided informed consent [36]. Patients and the public were not involved in the design or conduct of this secondary analysis. This secondary analysis used only de-identified, publicly available NHANES data.

## 3. Results

### 3.1. Participants

Of 9971 participants in NHANES 2015–2016 and 9254 in NHANES 2017–2018, 1865 and 1732 were aged 40–59 years, and 562 and 428 met all inclusion criteria (Fig. 1A); most exclusions were due to incomplete DXA or fasting laboratory data. The outcome was present in 316 (56.2%) and 234 (54.7%) participants, corresponding to survey-weighted prevalences of 53.6% (95% CI 46.1–61.8) and 51.3% (46.5–57.5). The cohorts had the same mean age (49.6 years). The validation cohort had fewer women (47.2% vs 53.2%), slightly lower BMI, waist circumference and VAT mass (absolute SMDs 0.17–0.18), higher diastolic blood pressure (SMD 0.27) and a different racial and ethnic composition, with more non-Hispanic Asian (21.3% vs 11.7%) and fewer non-Hispanic Black participants (16.6% vs 23.7%) (Table 1).

**Table 1.** Characteristics of the development and temporal validation cohorts.

| **Characteristic** | **Development<br>NHANES 2015–2016<br>(n=562)** | **Temporal validation<br>NHANES 2017–2018<br>(n=428)** | **SMD** |
|---|---|---|---|
| Age, years | 49.6 (5.8) | 49.6 (5.7) | −0.01 |
| Female sex | 299 (53.2) | 202 (47.2) | −0.12 |
| **Race and ethnicity** |  |  |  |
| Mexican American | 93 (16.5) | 65 (15.2) | −0.04 |
| Other Hispanic | 89 (15.8) | 49 (11.4) | −0.13 |
| Non-Hispanic White | 167 (29.7) | 123 (28.7) | −0.02 |
| Non-Hispanic Black | 133 (23.7) | 71 (16.6) | −0.18 |
| Non-Hispanic Asian | 66 (11.7) | 91 (21.3) | 0.26 |
| Other or multiracial | 14 (2.5) | 29 (6.8) | 0.20 |
| **Body size and composition** |  |  |  |
| BMI, kg/m² | 30.1 (6.9) | 28.9 (6.0) | −0.18 |
| Waist circumference, cm | 101.3 (15.9) | 98.5 (14.7) | −0.18 |
| Body fat, % | 34.6 (8.4) | 33.6 (8.1) | −0.12 |
| VAT mass, g | 627 (296) | 578 (265) | −0.17 |
| Trunk fat mass, kg | 14.7 (6.4) | 13.9 (5.8) | −0.13 |
| Total fat mass, kg | 29.5 (11.8) | 27.6 (10.6) | −0.17 |
| **Outcome components** |  |  |  |
| Elevated blood pressure | 276 (49.1) | 191 (44.6) | −0.09 |
| Elevated fasting glucose | 372 (66.2) | 314 (73.4) | 0.16 |
| Elevated triglycerides | 145 (25.8) | 121 (28.3) | 0.06 |
| Low HDL cholesterol | 163 (29.0) | 133 (31.1) | 0.05 |
| High cardiometabolic risk (≥2 components) | 316 (56.2) | 234 (54.7) | −0.03 |
| **Clinical measurements** |  |  |  |
| Systolic blood pressure, mmHg | 125.7 (18.3) | 123.2 (16.7) | −0.14 |
| Diastolic blood pressure, mmHg | 73.2 (11.4) | 76.2 (10.6) | 0.27 |
| Fasting glucose, mg/dL, median (IQR) | 104 (97–116) | 105 (99–115) | 0.03 |
| Triglycerides, mg/dL, median (IQR) | 99 (65–151) | 101 (68–156) | 0.06 |
| HDL cholesterol, mg/dL | 54.1 (16.3) | 52.1 (15.0) | −0.13 |

Values are unweighted mean (SD), median (interquartile range) or n (%). SMD is the standardised mean difference between cohorts (validation minus development); for medians it was computed from means and SDs. The analysed samples had no missing values. Outcome components are defined in Section 2.3. Survey-weighted outcome prevalence was 53.6% (95% CI 46.1–61.8) in development and 51.3% (46.5–57.5) in validation. BMI=body mass index. HDL=high-density lipoprotein. IQR=interquartile range. VAT=visceral adipose tissue.

Within each cohort, participants with the outcome had markedly higher VAT (SMD 0.94 and 0.85), BMI and waist circumference, whereas their BF% was barely higher (SMD 0.08 and 0.16) (Supplementary Table S1). The small overall difference in BF% reflected sex: men had a lower BF% but a higher outcome prevalence than women (development: 63.9% vs 49.5%), and within each sex BF% was moderately higher in participants with the outcome (SMD 0.38–0.57), though less so than VAT (SMD 0.74–0.95) (Supplementary Table S2).

### 3.2. Discrimination

With logistic regression, the development OOF AUC was 0.725 (95% CI 0.682–0.767) for F0, 0.724 (0.681–0.765) for F1a, 0.755 (0.714–0.793) for F1b and 0.768 (0.728–0.805) for F1c (Table 2; Fig. 2A). In temporal validation, the corresponding values were 0.702 (0.651–0.750), 0.704 (0.653–0.752), 0.744 (0.696–0.791) and 0.759 (0.713–0.805) (Fig. 2B). Elastic-net F1c, the configuration selected by the frozen rule, performed almost identically (0.768 [0.728–0.806] and 0.759 [0.713–0.805]). Across all 30 configurations, the point estimates of feature sets containing VAT exceeded those of feature sets without VAT for every algorithm in both cohorts (Supplementary Fig. S2; Supplementary Table S3). The highest validation AUC, 0.763, belonged to the elastic-net distribution branch, whose calibration slope was 1.73; it was not selected, because selection used development data only. The XGBoost log-VAT and VAT branches produced identical predictions, so the 30 configurations comprised 29 distinct models.

**Fig. 2.**
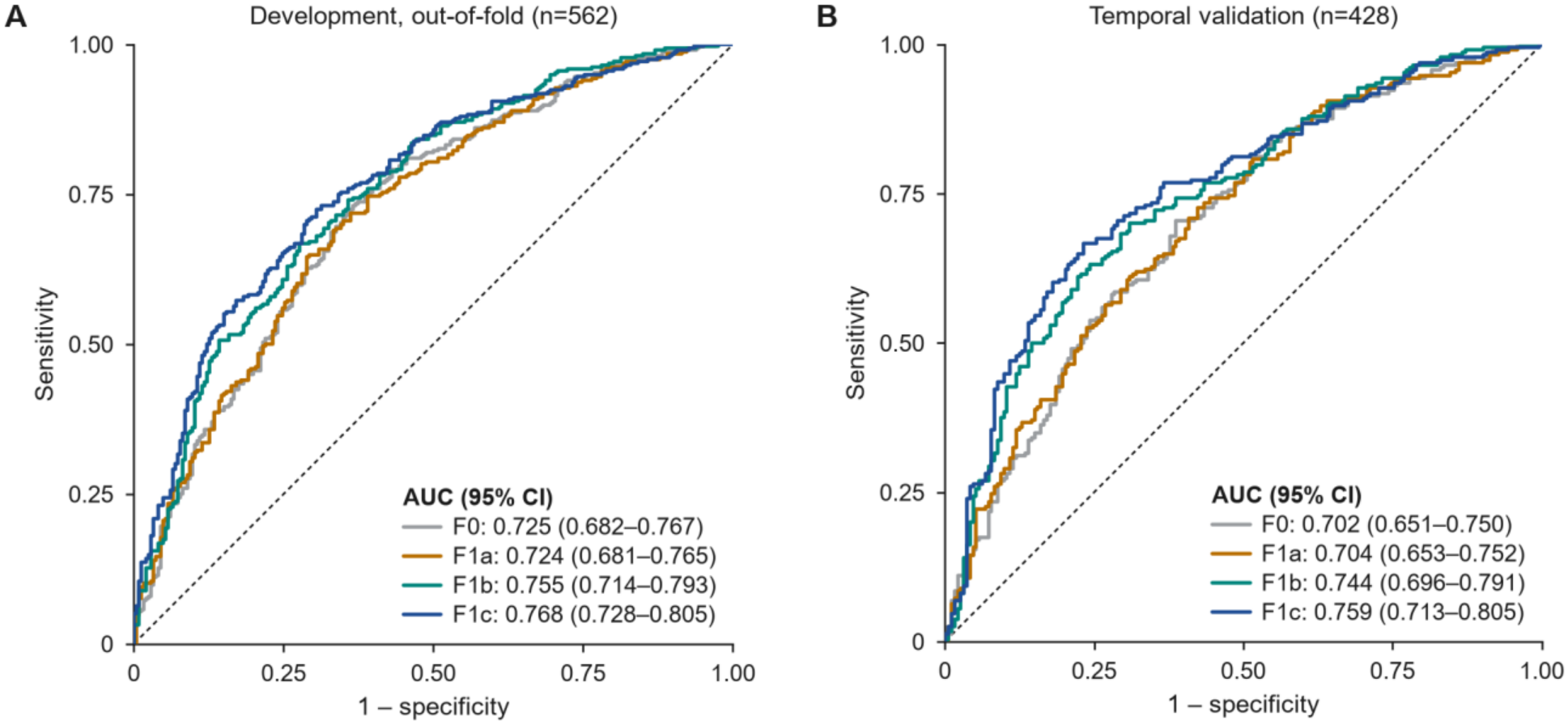
Discrimination of the core logistic regression models. Receiver operating characteristic curves of logistic regression F0 (age, sex, BMI and waist circumference), F1a (F0 plus body fat percentage), F1b (F0 plus VAT mass) and F1c (F0 plus both). (A) Out-of-fold predictions from nested cross-validation in the development cohort (n=562). (B) Frozen models scored once in the temporal validation cohort (n=428). 95% CIs are percentiles of 2000 outcome-stratified bootstrap resamples. The dashed line indicates no discrimination. AUC=area under the receiver operating characteristic curve. VAT=visceral adipose tissue.

**Table 2.**
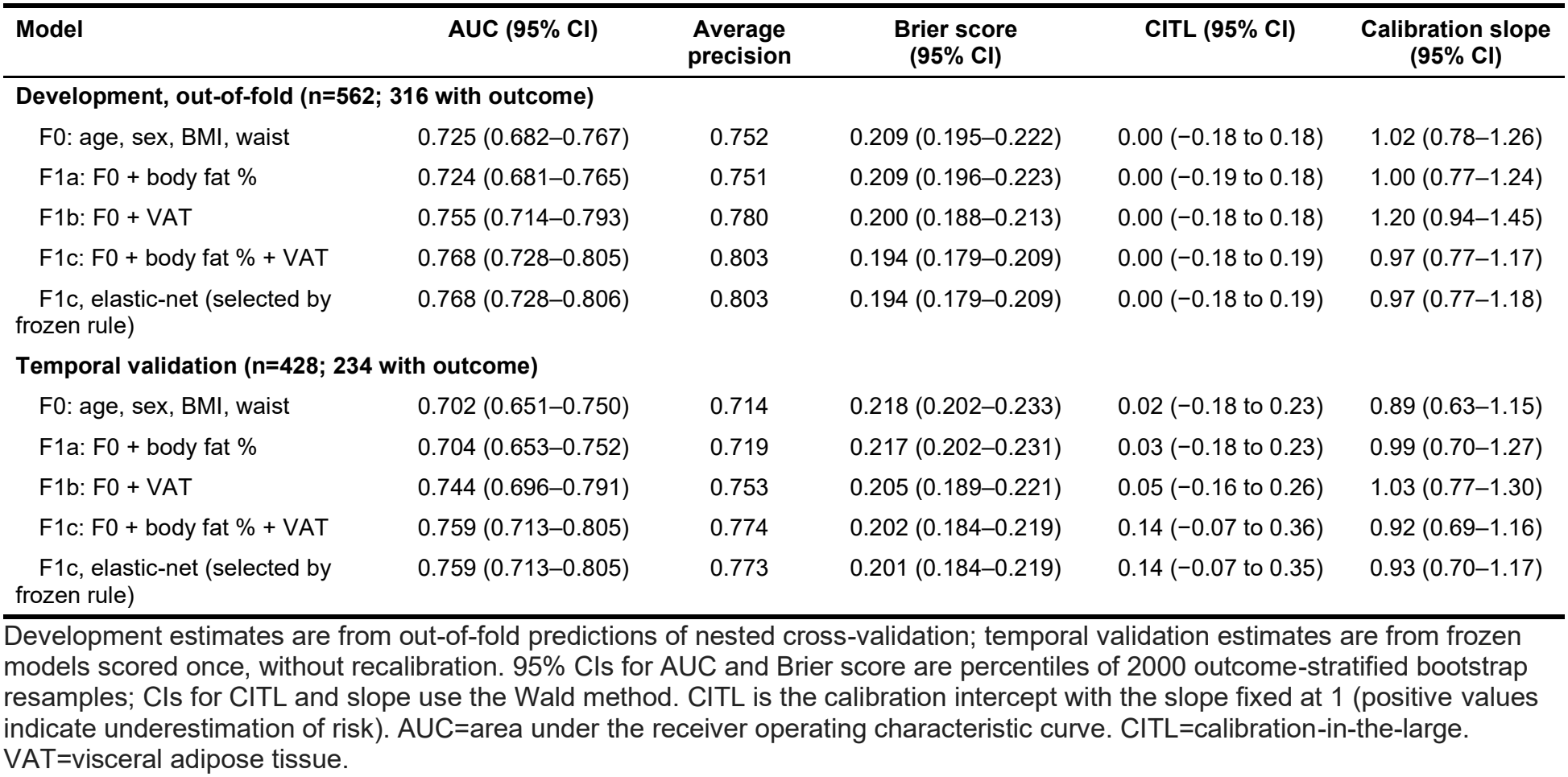
Performance of the core logistic regression models and of the model selected by the frozen rule.

| **Model** | **AUC (95% CI)** | **Average precision** | **Brier score (95% CI)** | **CITL (95% CI)** | **Calibration slope (95% CI)** |
|---|---|---|---|---|---|
| **Development, out-of-fold (n=562; 316 with outcome)** |  |  |  |  |  |
| F0: age, sex, BMI, waist | 0.725 (0.682–0.767) | 0.752 | 0.209 (0.195–0.222) | 0.00 (−0.18 to 0.18) | 1.02 (0.78–1.26) |
| F1a: F0 + body fat % | 0.724 (0.681–0.765) | 0.751 | 0.209 (0.196–0.223) | 0.00 (−0.19 to 0.18) | 1.00 (0.77–1.24) |
| F1b: F0 + VAT | 0.755 (0.714–0.793) | 0.780 | 0.200 (0.188–0.213) | 0.00 (−0.18 to 0.18) | 1.20 (0.94–1.45) |
| F1c: F0 + body fat % + VAT | 0.768 (0.728–0.805) | 0.803 | 0.194 (0.179–0.209) | 0.00 (−0.18 to 0.19) | 0.97 (0.77–1.17) |
| F1c, elastic-net (selected by frozen rule) | 0.768 (0.728–0.806) | 0.803 | 0.194 (0.179–0.209) | 0.00 (−0.18 to 0.19) | 0.97 (0.77–1.18) |
| **Temporal validation (n=428; 234 with outcome)** |  |  |  |  |  |
| F0: age, sex, BMI, waist | 0.702 (0.651–0.750) | 0.714 | 0.218 (0.202–0.233) | 0.02 (−0.18 to 0.23) | 0.89 (0.63–1.15) |
| F1a: F0 + body fat % | 0.704 (0.653–0.752) | 0.719 | 0.217 (0.202–0.231) | 0.03 (−0.18 to 0.23) | 0.99 (0.70–1.27) |
| F1b: F0 + VAT | 0.744 (0.696–0.791) | 0.753 | 0.205 (0.189–0.221) | 0.05 (−0.16 to 0.26) | 1.03 (0.77–1.30) |
| F1c: F0 + body fat % + VAT | 0.759 (0.713–0.805) | 0.774 | 0.202 (0.184–0.219) | 0.14 (−0.07 to 0.36) | 0.92 (0.69–1.16) |
| F1c, elastic-net (selected by frozen rule) | 0.759 (0.713–0.805) | 0.773 | 0.201 (0.184–0.219) | 0.14 (−0.07 to 0.35) | 0.93 (0.70–1.17) |

Development estimates are from out-of-fold predictions of nested cross-validation; temporal validation estimates are from frozen models scored once, without recalibration. 95% CIs for AUC and Brier score are percentiles of 2000 outcome-stratified bootstrap resamples; CIs for CITL and slope use the Wald method. CITL is the calibration intercept with the slope fixed at 1 (positive values indicate underestimation of risk). AUC=area under the receiver operating characteristic curve. CITL=calibration-in-the-large. VAT=visceral adipose tissue.

### 3.3. Incremental value

Adding VAT improved discrimination, whereas adding BF% alone did not (Table 3; Fig. 3). With logistic regression, ΔAUC for F1b versus F0 was 0.0296 (0.0088–0.0502) in development and 0.0425 (0.0185–0.0667) in validation, and for F1c versus F0 it was 0.0427 (0.0178–0.0692) and 0.0569 (0.0276–0.0882). The Brier score fell by 0.0085 (0.0025–0.0143) and 0.0122 (0.0051–0.0192) with F1b, and by 0.0145 (0.0053–0.0236) and 0.0161 (0.0058–0.0266) with F1c. F1a changed the AUC by −0.0013 (−0.0095 to 0.0067) and 0.0023 (−0.0070 to 0.0112). Adding BF% to a model that already contained VAT (F1c vs F1b) gave ΔAUC of 0.0131 (−0.0017 to 0.0284) and 0.0144 (−0.0047 to 0.0345); the corresponding Brier score reductions were 0.0060 (0.0000 to 0.0117) and 0.0039 (−0.0029 to 0.0107).

**Fig. 3.**
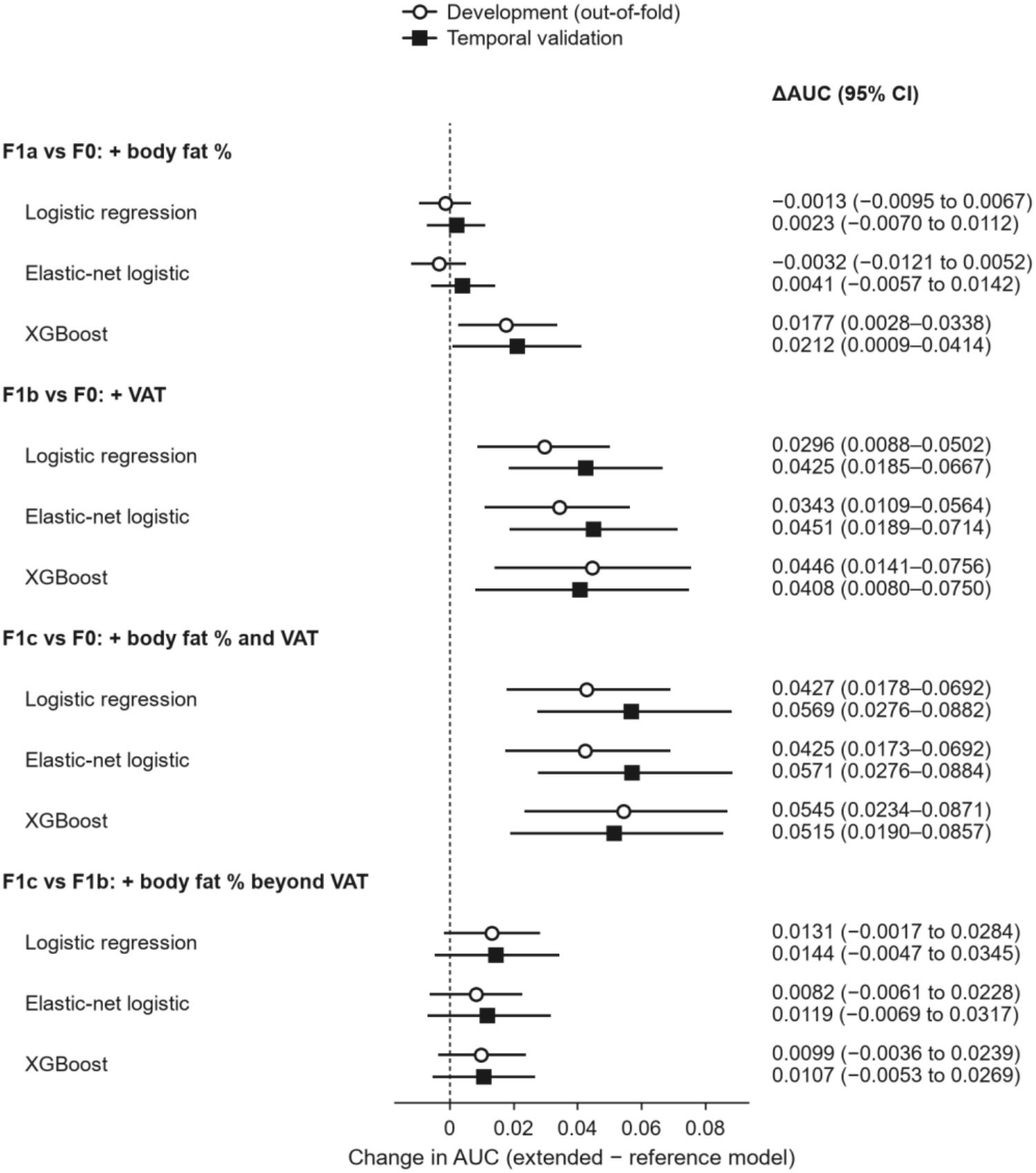
Paired change in AUC for the four comparisons across algorithms. Each row shows the change in AUC when the extended model is compared with its reference model in the same participants. Open circles show development out-of-fold estimates (n=562) and filled squares temporal validation estimates (n=428); horizontal lines are 95% CIs from 2000 outcome-stratified paired bootstrap resamples of fixed predictions. The dashed line marks no change. The primary comparisons were those with logistic regression; no adjustment was made for multiplicity. AUC=area under the receiver operating characteristic curve. VAT=visceral adipose tissue.

**Table 3.** Paired changes in AUC and Brier score for the four comparisons.

| **Comparison and algorithm** | **ΔAUC,<br>development** | **ΔAUC,<br>temporal validation** | **Brier reduction,<br>development** | **Brier reduction,<br>temporal validation** |
|---|---|---|---|---|
| **F1a vs F0 (+ body fat %)** |  |  |  |  |
| **Logistic regression (primary)** | **−0.0013**<br>(−0.0095 to 0.0067) | **0.0023**<br>(−0.0070 to 0.0112) | **−0.0005**<br>(−0.0032 to 0.0022) | **0.0010**<br>(−0.0018 to 0.0038) |
| Elastic-net | −0.0032<br>(−0.0121 to 0.0052) | 0.0041<br>(−0.0057 to 0.0142) | −0.0007<br>(−0.0034 to 0.0018) | 0.0010<br>(−0.0019 to 0.0040) |
| XGBoost | 0.0177<br>(0.0028–0.0338) | 0.0212<br>(0.0009–0.0414) | 0.0055<br>(0.0011–0.0103) | 0.0027<br>(−0.0047 to 0.0098) |
| **F1b vs F0 (+ VAT)** |  |  |  |  |
| **Logistic regression (primary)** | **0.0296**<br>(0.0088–0.0502) | **0.0425**<br>(0.0185–0.0667) | **0.0085**<br>(0.0025–0.0143) | **0.0122**<br>(0.0051–0.0192) |
| Elastic-net | 0.0343<br>(0.0109–0.0564) | 0.0451<br>(0.0189–0.0714) | 0.0109<br>(0.0043–0.0173) | 0.0124<br>(0.0049–0.0199) |
| XGBoost | 0.0446<br>(0.0141–0.0756) | 0.0408<br>(0.0080–0.0750) | 0.0171<br>(0.0072–0.0269) | 0.0107<br>(0.0004–0.0208) |
| **F1c vs F0 (+ body fat % and VAT)** |  |  |  |  |
| **Logistic regression (primary)** | **0.0427**<br>(0.0178–0.0692) | **0.0569**<br>(0.0276–0.0882) | **0.0145**<br>(0.0053–0.0236) | **0.0161**<br>(0.0058–0.0266) |
| Elastic-net | 0.0425<br>(0.0173–0.0692) | 0.0571<br>(0.0276–0.0884) | 0.0150<br>(0.0061–0.0239) | 0.0161<br>(0.0060–0.0263) |
| XGBoost | 0.0545<br>(0.0234–0.0871) | 0.0515<br>(0.0190–0.0857) | 0.0196<br>(0.0098–0.0298) | 0.0128<br>(0.0033–0.0226) |
| **F1c vs F1b (+ body fat % beyond VAT)** |  |  |  |  |
| **Logistic regression (primary)** | **0.0131**<br>(−0.0017 to 0.0284) | **0.0144**<br>(−0.0047 to 0.0345) | **0.0060**<br>(0.0000 to 0.0117) | **0.0039**<br>(−0.0029 to 0.0107) |
| Elastic-net | 0.0082<br>(−0.0061 to 0.0228) | 0.0119<br>(−0.0069 to 0.0317) | 0.0041<br>(−0.0016 to 0.0096) | 0.0037<br>(−0.0031 to 0.0103) |
| XGBoost | 0.0099<br>(−0.0036 to 0.0239) | 0.0107<br>(−0.0053 to 0.0269) | 0.0025<br>(−0.0009 to 0.0063) | 0.0021<br>(−0.0031 to 0.0073) |

ΔAUC is the extended minus the reference model; Brier reduction is the reference minus the extended model, so positive values indicate improvement for both. Estimates are paired on the same participants, with 95% CIs from 2000 outcome-stratified paired bootstrap resamples of fixed predictions (development n=562; temporal validation n=428). Logistic regression rows (bold) are the primary comparisons. No adjustment was made for multiplicity. AUC=area under the receiver operating characteristic curve. VAT=visceral adipose tissue.

Elastic-net gave similar results. With XGBoost, the VAT increments were of similar size and the increment of BF% beyond VAT again included zero, but adding BF% alone increased the AUC by 0.0177 (0.0028–0.0338) in development and 0.0212 (0.0009–0.0414) in validation; the XGBoost anthropometric model discriminated less well than the logistic one (AUC 0.692 vs 0.725 in development) (Supplementary Table S4).

The post hoc reclassification measures pointed in the same direction for VAT (Supplementary Table S9). For F1c versus F0, IDI was 0.0647 (0.0447–0.0840) in development and 0.0615 (0.0399–0.0841) in validation, and continuous NRI 0.560 (0.399–0.721) and 0.441 (0.260–0.626); for F1b versus F0, IDI was 0.0170 (0.0035–0.0301) and 0.0302 (0.0149–0.0453). In development, participants with and without the outcome contributed similarly to the continuous NRI of F1c versus F0 (0.259 [0.152–0.354] and 0.301 [0.179–0.415]); in validation, the gain came from participants without the outcome (0.381 [0.257–0.505] vs 0.060 [−0.068 to 0.197]). At a threshold of 0.50 in validation, F1c moved 37 participants without the outcome from high to low predicted risk and 8 from low to high, and 13 participants with the outcome from low to high and 20 from high to low (categorical NRI 0.120 [0.042–0.197]). For F1a versus F0, IDI and continuous NRI were negative in validation (−0.0072 [−0.0133 to −0.0013] and −0.271 [−0.459 to −0.085]). For F1c versus F1b, unlike ΔAUC, IDI (0.0476 [0.0341–0.0609] and 0.0313 [0.0158–0.0465]) and continuous NRI (0.474 [0.308–0.631] and 0.354 [0.163–0.544]) excluded zero in both cohorts; in validation, the continuous NRI component was 0.320 (0.186–0.454) among participants without and 0.034 (−0.094 to 0.162) among those with the outcome, and the categorical component among those with the outcome was negative (−0.038 [−0.073 to −0.004]).

At a threshold of 0.50, adding VAT alone changed classification little, whereas adding both DXA measures mainly increased specificity (Supplementary Table S11). In validation, sensitivity, specificity and positive predictive value were 72.6%, 56.2% and 66.7% for F0, 73.5%, 61.3% and 69.6% for F1b, and 69.7%, 71.1% and 74.4% for F1c. For F1b versus F0 the differences were 0.9 (−3.0 to 4.7), 5.2 (0.0 to 10.8) and 3.0 (0.0 to 6.2) percentage points, none of which excluded zero; for F1c versus F0 they were −3.0 (−8.1 to 1.7), 14.9 (8.8–21.6) and 7.8 (3.9–11.7) percentage points. In development, the differences for F1b versus F0 were all below 2 percentage points with intervals that included zero; for F1c versus F0, specificity increased by 5.3 (0.4–10.2) percentage points, and the intervals for sensitivity and positive predictive value included zero.

In the post hoc sensitivity analysis, adding waist-to-height ratio to F0 did not improve discrimination (ΔAUC −0.0003 [−0.0091 to 0.0086] in development and 0.0069 [−0.0007 to 0.0147] in validation); waist-to-height ratio was strongly correlated with waist circumference (r=0.93 in both cohorts). Added to the baseline that included waist-to-height ratio, VAT increased the AUC by 0.0332 (0.0123–0.0537) and 0.0371 (0.0153–0.0592), and VAT and BF% together by 0.0431 (0.0193–0.0674) and 0.0508 (0.0203–0.0836), close to the increments over F0 (Supplementary Table S12).

### 3.4. Calibration and decision curves

In development, OOF predictions were well calibrated in the large (CITL 0.00 for all four logistic models), with calibration slopes of 0.97–1.20. In validation, CITL ranged from 0.02 to 0.14 and the slopes from 0.89 to 1.03; for F1c, CITL was 0.14 (−0.07 to 0.36) and the slope 0.92 (0.69–1.16), and the ten-group calibration curve lay close to the diagonal (Table 2; Fig. 4A). In validation, the net benefit of F1c exceeded that of F0 at 51 of 76 thresholds, and the 95% CI of the difference excluded zero at 30 thresholds, 0.46–0.71 and 0.76–0.79 (Fig. 4B and C); at a threshold of 0.50 the difference was 0.051 (0.014–0.089), and it was never significantly negative. In development, the net benefit of F1c exceeded that of F0 at 58 thresholds, with intervals above zero at 27, mostly above 0.55 (Supplementary Fig. S1).

**Fig. 4.**
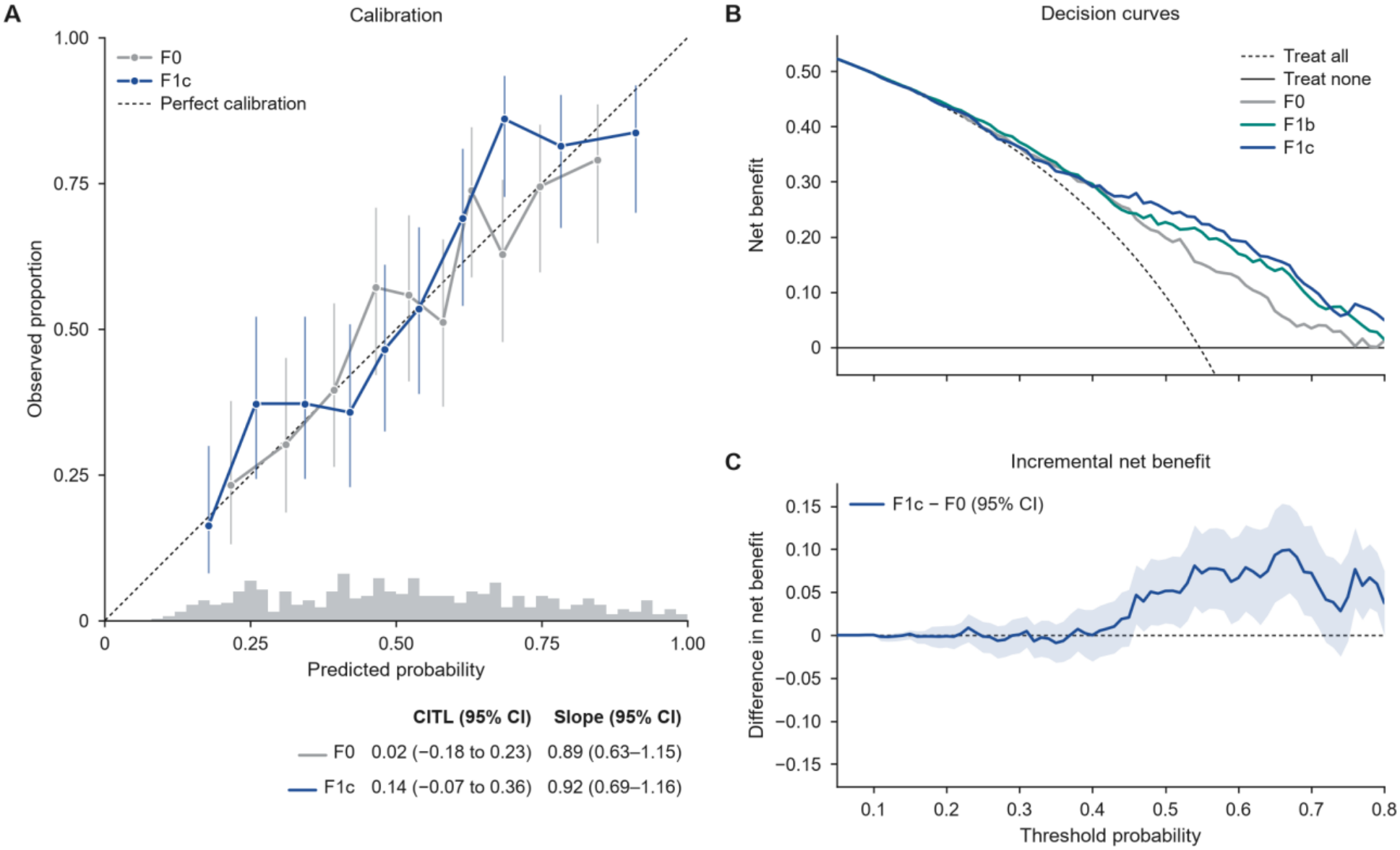
Calibration and decision curves in temporal validation. Logistic regression F0 and F1c in the temporal validation cohort (n=428). (A) Observed proportions against mean predicted probabilities in ten equal-size groups, with Wilson 95% CIs; the dashed line shows perfect calibration, and the grey histogram shows the distribution of F1c predictions. CITL (the intercept with the slope fixed at 1) and the calibration slope are shown with Wald 95% CIs. (B) Net benefit of F0, F1b and F1c over the prespecified threshold range of 0.05–0.80; the dashed and solid black lines show the treat-all and treat-none strategies. (C) Difference in net benefit between F1c and F0, with the 95% CI band from 2000 outcome-stratified paired bootstrap resamples. Predictions were not recalibrated. CITL=calibration-in-the-large.

### 3.5. Survey-weighted sensitivity analysis

With survey weights, AUCs were higher in development (F1c 0.804 [0.746–0.851]) and similar in validation (0.756 [0.644–0.835]). The weighted increments for VAT were close to the unweighted ones: 0.0325 (0.0118–0.0543) and 0.0418 (0.0142–0.0763) for F1b, and 0.0537 (0.0266–0.0758) and 0.0550 (0.0268–0.0849) for F1c (Supplementary Fig. S3; Supplementary Table S5). The weighted increment of BF% alone included zero in both cohorts, as did that of BF% beyond VAT (0.0212 [−0.0001 to 0.0425] in development and 0.0132 [−0.0208 to 0.0511] in validation), although in development adding BF% to VAT reduced the weighted Brier score by 0.0108 (0.0026–0.0181). The Rao–Wu intervals were 1.35–1.59 times as wide as those of the earlier unscaled analysis, and their bootstrap standard errors agreed with Taylor linearisation (for example, 0.0149 vs 0.0139 for F1c versus F0 in validation). With the unscaled intervals, the development increment of BF% beyond VAT had appeared to exclude zero (0.0053–0.0353).

### 3.6. Model explanations

In logistic regression F1c, VAT and BF% had the largest mean absolute cross-fitted contributions (0.802 and 0.728 log-odds), followed by female sex (0.426) and waist circumference (0.423) (Fig. 5B). The standardised coefficient of VAT was positive in all five outer folds (mean 1.006; range 0.784–1.172), whereas that of BF% was negative in all five (mean −0.865; range −1.226 to −0.360) (Fig. 5A). The mean contribution of BF% hardly differed between participants with and without the outcome (−0.04 vs 0.03 log-odds), whereas that of VAT separated them (0.38 vs −0.47). BF% and VAT were moderately correlated overall (r=0.37) and more strongly within sex (0.75 in men and 0.61 in women).

**Fig. 5.**
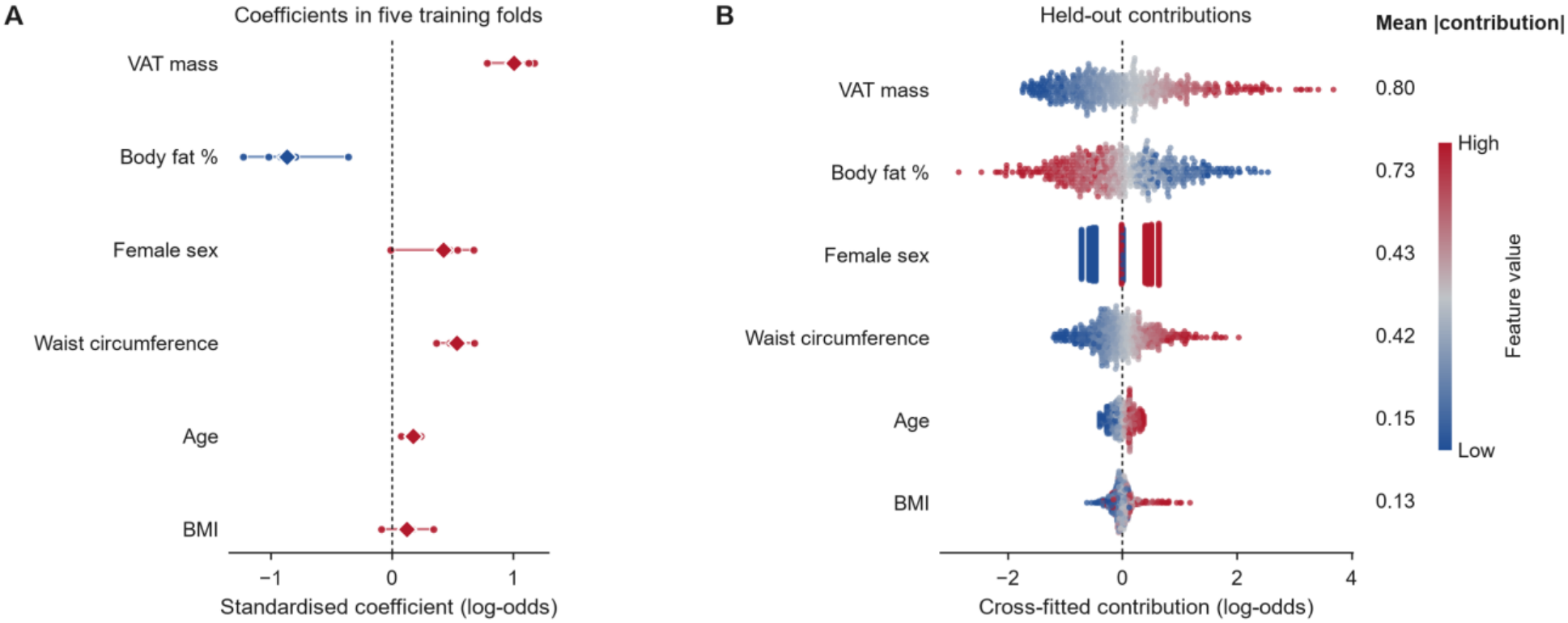
Cross-fitted explanation of logistic regression F1c in the development cohort. All values come from outer-fold models that had not been trained on the participant concerned (n=562). (A) Standardised coefficients in the five outer training folds (dots) and their mean (diamonds); red indicates a positive and blue a negative mean coefficient; the sex coefficient compares women with men. (B) Cross-fitted contributions (log-odds) for each participant, with features ordered by mean absolute contribution (right-hand column); colours show each feature’s value scaled between its 5th and 95th percentiles (women coded as high). Contributions are products of standardised coefficients and standardised predictor values, not Shapley values, and do not indicate incremental value or causal effects. VAT=visceral adipose tissue.

In the post hoc descriptive analysis of DXA fat distribution, every depot was larger in participants with the outcome, to different degrees: the SMD was 0.94 and 0.85 for VAT, 0.34 and 0.40 for abdominal subcutaneous fat, and 0.14 and 0.17 for gynoid fat (Supplementary Table S10). The android-to-gynoid fat ratio separated the groups nearly as much as VAT overall (0.82 and 0.73) and did so in men (0.88 and 0.87) and in women (0.69 and 0.70). The ratio of VAT to abdominal subcutaneous fat separated them in women (0.74 and 0.80) but hardly in men (0.18 and 0.14).

### 3.7. Race and ethnicity

Point estimates of the F1c-versus-F0 increment were positive in all six race and ethnicity groups in both cohorts, from 0.006 (non-Hispanic Asian, validation, n=91) to 0.143 (other or multiracial, development, n=14), but most intervals were wide and included zero (Supplementary Fig. S4; Supplementary Table S6). These estimates do not establish differences between groups.

## 4. Discussion

In two NHANES cycles analysed with frozen models, DXA-measured VAT added a reproducible increment to age, sex, BMI and waist circumference for concurrent cardiometabolic risk stratification in middle-aged adults, whereas total body fat percentage added nothing on its own in the linear models and its contribution to discrimination beyond VAT was uncertain. Adding VAT increased the AUC by about 0.03 in development and 0.04 in temporal validation, adding both DXA measures increased it by about 0.04 and 0.06, and both additions reduced the Brier score. The VAT increments were consistent across three algorithms, in survey-weighted analyses with design-based intervals and on post hoc reclassification measures, calibration of the main model was acceptable in validation, and its net benefit exceeded that of the anthropometric model over part of the threshold range.

These findings extend our earlier analysis of NHANES 2011–2014, in which DXA BF% and VAT, entered together, were the only body-composition addition with a reproducible increment (ΔAUC 0.0209 in both cohorts), and appendicular lean mass and grip strength added nothing further [13]. The present cycles do not overlap with those samples, so an adiposity increment beyond anthropometry has now been observed in four non-overlapping NHANES cycles from 2011 to 2018, and the present analysis indicates that it is carried mainly by VAT. The increments in 2015–2018 were two to nearly three times as large as those in 2011–2014. The earlier samples additionally required complete grip-strength data and had a lower outcome prevalence (49.0% and 45.0% vs 56.2% and 54.7%), and the confidence intervals overlap, so the difference may reflect sampling variation and sample composition rather than a change over time.

Our results agree with imaging studies in which VAT, more than subcutaneous fat, was associated with metabolic risk factors after accounting for BMI and waist circumference [2] and with incident metabolic syndrome across BMI categories [4]. A recent NHANES analysis found that VAT discriminated the metabolic syndrome well but was not clearly superior to waist circumference as a single marker [10]. The two findings are compatible: a measure can perform similarly to waist circumference on its own and still add information when combined with it, because incremental value depends on the information not already carried by the reference model [11]. Nor was the increment explained by a cheaper anthropometric index: waist-to-height ratio, which has been reported to discriminate cardiometabolic risk better than BMI or waist circumference [22], added nothing to a model that already contained both, and the VAT increment was similar when it was included. Increments of 0.03–0.06 in AUC are modest in absolute terms, but the AUC changes little when a new predictor is added to a model that already discriminates reasonably well [12]; the accompanying reductions in the Brier score and the gains in net benefit point in the same direction.

The behaviour of BF% needs comment. Overall, BF% barely differed between participants with and without the outcome, largely because women had a higher BF% but a lower outcome prevalence than men [37]; within each sex, BF% was moderately higher in participants with the outcome. In the linear models this information was already captured by sex, BMI and waist circumference, so BF% alone added nothing to discrimination, and in validation its IDI and continuous NRI were negative. Once VAT was in the model, however, the coefficient of BF% was consistently negative: among people with the same VAT, BMI, waist circumference and sex, a higher BF% was associated with a lower predicted risk. This is a conditional association, not evidence that any fat depot is protective: in our descriptive analysis every depot measured, including abdominal subcutaneous and gynoid fat, was larger in participants with the outcome, and abdominal subcutaneous fat was also associated with metabolic risk factors in the Framingham Heart Study [2]. The depots differed in degree, however, decreasing from VAT through abdominal subcutaneous fat to gynoid fat, and the android-to-gynoid fat ratio separated the outcome groups in both sexes. One interpretation is therefore that, at a given visceral fat mass, a higher total fat percentage indicates a larger share of fat in depots that carry less risk, particularly in the lower body, where fat may buffer excess fatty acids [7,38,39]. The ratio of visceral to subcutaneous fat has been associated with cardiometabolic risk beyond BMI and VAT in both women and men [40]. In our unadjusted descriptive comparison, however, the ratio of VAT to abdominal subcutaneous fat separated the outcome groups well in women but hardly in men; this may reflect sex differences in fat distribution [37] or the lack of adjustment, since in that study adjustment for BMI generally strengthened the associations in men. We did not test these interpretations: the fat-distribution measures were examined only descriptively, after validation scoring, and were not among the prespecified predictors; the BF% coefficient is conditional on correlated predictors (the correlation between BF% and VAT was 0.75 in men and 0.61 in women); and the contribution of BF% beyond VAT to discrimination was uncertain. Sex-specific models that include visceral, abdominal subcutaneous and lower-body fat should be prespecified to examine them.

The absence of a BF% increment depended on the algorithm. With XGBoost, whose anthropometric model discriminated less well, adding BF% alone produced a small increment in both cohorts. Tree ensembles can combine BF% with sex and body size without these terms being specified, which may partly explain this; the XGBoost increment of BF% beyond VAT, like those of the linear models, included zero. The VAT increment, by contrast, was similar for all three algorithms.

The conclusion about BF% beyond VAT also depended on the metric. IDI and continuous NRI excluded zero in both cohorts, whereas the prespecified ΔAUC, the Brier score and the survey-weighted ΔAUC did not. IDI and NRI were proposed to offer information beyond the AUC [29], but the continuous NRI can overstate the incremental value of a marker even in independent validation data [31], and with IDI and NRI poorly calibrated models may appear advantageous, whereas the AUC and the Brier score cannot be inflated in this way [41]. In validation, moreover, the reclassification gain of adding BF% to VAT came from participants without the outcome, and at a threshold of 0.50 more participants with the outcome were moved to lower than to higher risk. We therefore based our conclusion on the prespecified ΔAUC and regard the contribution of BF% beyond VAT as uncertain; for VAT itself, all measures pointed in the same direction.

The phenotype studied here is defined by blood pressure and routine laboratory tests, which are cheaper than DXA, and our findings do not support DXA as a replacement for those measurements. Their relevance lies in identifying which body-composition information adds to anthropometry. Where DXA scans are already performed, for example for bone density or body composition assessment, VAT is available at no additional cost and may help to identify people whose cardiometabolic risk is underestimated by BMI and waist circumference. Whether the increment is large enough to change clinical decisions cannot be answered from these data. At a single threshold of 0.50, the changes in sensitivity, specificity and positive predictive value after adding VAT alone had intervals that included zero; adding both DXA measures increased specificity by 14.9 percentage points in validation and 5.3 in development, with a small loss of sensitivity whose interval included zero, so that the gain was mainly a reduction in false-positive classifications. The decision-curve gains were concentrated at thresholds of about 0.45–0.70, which correspond to fairly high-risk classification rules; because no intervention or DXA cost was specified, these curves are exploratory [28]. Evaluation against incident disease, and of other simple proxies for VAT, is needed before clinical use [5].

The study has several strengths. The adiposity signal was identified in earlier cycles and examined in later, non-overlapping ones with the same outcome definition. Waist circumference was excluded from the outcome, predictors entered through a whitelist, and all preprocessing and tuning took place within training folds. All comparisons were paired on the same participants, frozen models were scored once in the validation cohort, and all reported metrics were reproduced from the archived predictions with independent code. Survey-weighted intervals were obtained with an appropriate rescaling bootstrap and checked against linearisation, and model explanations were cross-fitted and kept separate from the assessment of incremental value.

The study also has limitations. First, it was cross-sectional and addresses a concurrent phenotype, not incident disease or causality. Second, the complete-case requirements for DXA and fasting laboratory data retained only 30.1% of age-eligible participants in development; weighting addresses unequal selection probabilities but not this restriction, and the outcome prevalence was higher than in the earlier cycles, which suggests enrichment for metabolic risk. Third, the validation cohort differed from the development cohort in racial and ethnic composition, and the fasting-time rule excluded 19 validation participants with an unrecorded fasting time but none in development, so the two cohorts were not selected in exactly the same way. Fourth, the main model was designated after validation scoring, although logistic regression was the prespecified algorithm for the primary comparisons and differed from the selected elastic-net model by less than 0.001 in OOF AUC (0.7680 vs 0.7683); and because the lock on the validation files was procedural and its record was not updated after scoring, the audit trail is incomplete. Fifth, the specification was exploratory, with 30 configurations (29 distinct) and no adjustment for multiplicity; the reclassification measures, the classification measures at a fixed threshold, the fat-distribution analysis and the waist-to-height ratio models were added after validation scoring, and the last of these was the only analysis for which further models were fitted; the fixed-prediction bootstrap does not capture model-fitting uncertainty; and the samples were modest for developing more complex models [42]. Sixth, the weighted analysis used the analysed samples rather than a full domain analysis. Seventh, several prespecified analyses were not executed: a standard five-component metabolic syndrome outcome, literature-based VAT thresholds and formal interaction analyses by race and ethnicity. Eighth, the urine pregnancy test file was not part of the frozen data package, so pregnancy exclusion relied on the recorded examination status, although pregnant participants were ineligible for DXA. Finally, the age range was limited to 40–59 years, and validation within one survey programme does not replace external validation in other populations and settings [43].

## 5. Conclusions

In middle-aged NHANES participants, DXA-measured VAT added reproducible information to age, sex, BMI and waist circumference for concurrent cardiometabolic risk stratification, whereas total body fat percentage added little on its own and its contribution to discrimination beyond VAT was uncertain. Together with our earlier analysis of NHANES 2011–2014, these results locate the incremental value of DXA adiposity mainly in visceral fat. Prospective and external evaluations, and prespecified, sex-specific tests of the role of subcutaneous and lower-body fat, are needed.

## Data Availability

All data used in this study are openly available from the National Health and Nutrition Examination Survey at https://wwwn.cdc.gov/nchs/nhanes/. The analysis code and aggregate results are available from the corresponding author on reasonable request.

## Abbreviations

AUC: area under the receiver operating characteristic curve
BF%: body fat percentage
BMI: body mass index
CI: confidence interval
CITL: calibration-in-the-large
DXA: dual-energy X-ray absorptiometry
HDL: high-density lipoprotein
IDI: integrated discrimination improvement
NHANES: National Health and Nutrition Examination Survey
NRI: net reclassification improvement
OOF: out-of-fold
PSU: primary sampling unit
SMD: standardised mean difference
VAT: visceral adipose tissue

## Declarations

### Related manuscript

The earlier analysis of NHANES 2011–2014 cited in the Introduction and Discussion is reported in a separate manuscript, which is available as a preprint [13]. The two analyses use non-overlapping survey cycles; the earlier results motivated the present study and were not used in any model fitting or evaluation reported here.

### Data availability

NHANES public-use data are available from the National Center for Health Statistics (https://wwwn.cdc.gov/nchs/nhanes/). The analysis code and aggregate results are available from the corresponding author on reasonable request.

### Declaration of generative AI and AI-assisted technologies in the manuscript preparation process

During the preparation of this work the authors used Claude (Anthropic) and ChatGPT/Codex (OpenAI) to assist with analysis code, figure generation, drafting and translation. After using these tools, the authors reviewed and edited the content as needed and take full responsibility for the content of the published article.

## Acknowledgements

We thank the NHANES participants and the staff of the National Center for Health Statistics.

