## Supplementary Material for "Visceral adipose tissue rather than total body fat percentage adds to anthropometry in concurrent cardiometabolic risk stratification: NHANES 2015–2018 with temporal validation"

#### Contents


Supplementary Methods S1. Variable definitions
Supplementary Methods S2. Validation data-access history and deviations from the analysis specification
Supplementary Methods S3. Survey-weighted sensitivity analysis
Supplementary Table S1. Characteristics by outcome status within each cohort
Supplementary Table S2. Body composition by sex and outcome status
Supplementary Table S3. Performance of all 30 configurations
Supplementary Table S4. Paired increments for all comparisons, algorithms and cohorts
Supplementary Table S5. Survey-weighted sensitivity analysis
Supplementary Table S6. Performance by race and ethnicity
Supplementary Table S7. Hyperparameters of the frozen pipelines
Supplementary Table S8. TRIPOD+AI checklist
Supplementary Table S9. Integrated discrimination improvement and net reclassification improvement (post hoc)
Supplementary Table S10. DXA fat distribution by sex and outcome status (post hoc)
Supplementary Table S11. Sensitivity, specificity and predictive values at a threshold of 0.50 (post hoc)
Supplementary Table S12. Sensitivity analysis with waist-to-height ratio (post hoc)
Supplementary Fig. S1. Calibration and decision curves in the development cohort
Supplementary Fig. S2. AUC of all 30 configurations
Supplementary Fig. S3. Survey-weighted change in AUC
Supplementary Fig. S4. Change in AUC by race and ethnicity

#### Supplementary Methods S1. Variable definitions

Suffixes _I and _J denote the 2015–2016 and 2017–2018 cycles. Values outside the plausibility ranges were set to missing. Only the predictors listed in Section 2.4 entered the models; all other variables were used for eligibility, outcome definition, description or weighting.

| Variable | NHANES file | NHANES variable(s) | Definition and processing |
| --- | --- | --- | --- |
| Age | DEMO_I / DEMO_J | RIDAGEYR | Age at screening, years; analysis restricted to 40–59 |
| Sex | DEMO_I / DEMO_J | RIAGENDR | Male or female (predictor coded female=1) |
| Race and ethnicity | DEMO_I / DEMO_J | RIDRETH3 | Six categories; descriptive and subgroup analyses only (not a predictor) |
| Pregnancy | DEMO_I / DEMO_J | RIDEXPRG | Excluded if recorded as pregnant at the examination; pregnant participants were also ineligible for DXA |
| Height, BMI, waist circumference | BMX_I / BMX_J | BMXHT, BMXBMI, BMXWAIST | Plausibility ranges: height 100–250 cm, BMI 10–100 $kg/m^2$, waist 40–250 cm |
| Waist-to-height ratio (post hoc) | BMX_I / BMX_J | BMXWAIST; BMXHT | Waist circumference divided by height (both in cm); post hoc sensitivity analysis only, not in any of the 30 frozen models |
| Whole-body DXA status; body fat % | DXX_I / DXX_J | DXAEXSTS; DXDTOPF | Complete scan (DXAEXSTS=1); whole-body fat percentage, range 1–75% |
| Total and trunk fat mass | DXX_I / DXX_J | DXDTOFAT; DXXTRFAT | Grams converted to kg (ranges 1–200 and 0.1–120 kg); trunk fat not exceeding total fat |
| VAT mass | DXXAG_I / DXXAG_J | DXXVFATM; DXXAGST | Visceral adipose tissue mass (g) at about L4–L5; valid android/gynoid region (DXXAGST=1); range 1–5000 g |
| Abdominal subcutaneous and gynoid fat (post hoc) | DXXAG_I / DXXAG_J | DXXSATM; DXXTATM; DXXGYFM; DXXAGRAT | Abdominal subcutaneous fat mass (g, fat outside the abdominal cavity at about L4–L5), total abdominal fat mass (g), gynoid fat mass (g) and android-to-gynoid fat ratio; descriptive analysis only, not used in any model |
| Blood pressure | BPX_I / BPX_J | BPXSY1–4; BPXDI1–4 | Mean of readings 2–4 when available, otherwise mean of all readings; valid ranges 60–260 and 0–160 mmHg |
| Antihypertensive medication | BPQ_I / BPQ_J | BPQ050A | Now taking prescribed medicine for hypertension (yes only) |
| Fasting glucose | GLU_I / GLU_J | LBXGLU | Plasma glucose (mg/dL), range 20–1000 |
| Triglycerides | TRIGLY_I / TRIGLY_J | LBXTR | Serum triglycerides (mg/dL), range 10–3000 |
| HDL cholesterol | HDL_I / HDL_J | LBDHDD | Direct HDL cholesterol (mg/dL), range 5–250 |
| Diabetes and treatment | DIQ_I / DIQ_J | DIQ010; DIQ050; DIQ070 | Doctor-diagnosed diabetes; insulin use; glucose-lowering pill use (yes only) |
| Fasting time | FASTQX_I / FASTQX_J | PHAFSTHR; PHAFSTMN | Hours plus minutes/60; 8–24 h required (missing hours excluded) |
| Fasting-subsample weight | GLU / TRIGLY | WTSAF2YR | Positive weight required; used in the weighted sensitivity analysis |
| Survey design | DEMO_I / DEMO_J | SDMVSTRA; SDMVPSU | Masked variance strata and pseudo-PSUs (weighted sensitivity analysis only) |

#### Supplementary Methods S2. Validation data-access history and deviations from the analysis specification

(a) Timeline. Dates are China Standard Time (UTC+8). The lock on the 2017–2018 files was a documented procedural rule (no parsing, counting or inspection before the final scoring run), not a file-system access control.

| Date | Event | Use of validation data | Effect on models |
| --- | --- | --- | --- |
| 9 Sep 2026 | Data bundle built from NCHS downloads (60 files with SHA-256 | 2017–2018 files stored as a separate archive with a procedural | — |

| Date | Event | Use of validation data | Effect on models |
|---|---|---|---|
| | manifest) | lock record (status: locked, unconsumed; not parsed) | |
| 14 Sep 2026 | Training run: analysis specification saved; development cohort built; nested cross-validation of 30 configurations; final refits saved with SHA-256 checksums | None before all 30 pipelines were frozen | Models, hyperparameters and selection rule fixed |
| 14 Sep 2026 | Same run: 2017–2018 cohort built from the raw files and scored once; bootstrap, calibration and decision-curve evaluation | Raw validation files parsed (first parsing according to project records); fasting-time rule excluded 19 participants | None (no refitting, tuning or recalibration) |
| 19 Sep 2026 | Supplementary analyses: Table 1, unscaled weighted bootstrap, cross-fitted explanations, race and ethnicity subgroups; logistic regression F1c designated as main reported model; disclosure document written | Exported cohort and prediction files only | None |
| 21 Sep 2026 | Project archive assembled with SHA-256 manifest; first draft | None | — |
| 22 Sep 2026 | This report: all metrics recomputed from archived predictions; weighted analysis re-estimated with Rao–Wu rescaling; CITL and incremental net benefit added | Exported cohort and prediction files only | None |
| 23–24 Sep 2026 | Revision: IDI and NRI computed from archived predictions; post hoc descriptive analysis of DXA fat distribution (abdominal subcutaneous fat, gynoid fat and ratios) | DXXAG files of both cycles read for descriptive statistics only; access logged | None |
| 13 Oct 2026 | Revision: sensitivity, specificity and predictive values at a threshold of 0.50 computed from archived predictions; post hoc sensitivity analysis with waist-to-height ratio (three additional logistic regression pipelines fitted in the development cohort with the original code, grid, folds and seeds) | Exported cohort and prediction files only; the three additional pipelines were scored once on the exported validation cohort | None of the 30 frozen models refitted or changed; three additional models fitted |

(b) Deviations and disclosures

| Item | Description | Handling |
|---|---|---|
| Main reported model | The frozen rule selected elastic-net F1c (OOF AUC 0.7683); logistic regression F1c (0.7680) was designated as the main reported model after validation scoring | Logistic regression was the prespecified algorithm for the primary comparisons; elastic-net F1c reported alongside (Table 2) |
| Lock record | The lock on the 2017–2018 files was procedural (a documented rule, not file-system access control) and its record was not updated after scoring | Validation cohort described as temporally separated, not untouched |
| Fasting-time rule | Missing fasting hours led to exclusion of 19 validation participants with positive fasting weights; none in development | Not re-run, to preserve single use of the validation cohort; reported as a limitation |
| Weighted intervals | The earlier supplementary analysis resampled all PSUs per stratum without rescaling (variance about halved with two PSUs per stratum) | Replaced by a Rao–Wu rescaling bootstrap checked against linearisation |
| Duplicate configuration | XGBoost predictions of the log-VAT branch were identical to those of the VAT branch | 30 configurations comprise 29 distinct models |
| Post hoc metrics | CITL, the incremental net benefit, IDI and NRI (with bootstrap intervals) were not in the original evaluation output; nor were predictive values or bootstrap intervals and paired differences for sensitivity and specificity at a threshold of 0.50 (the output contained point estimates of sensitivity and specificity at that threshold) | Computed from archived predictions with the original bootstrap resamples; conclusions about body fat percentage beyond VAT rest on the prespecified $\Delta$AUC |
| Post hoc descriptive analysis | Abdominal subcutaneous and gynoid fat and their ratios were examined after validation scoring; they were not prespecified and did not enter any model | Reported descriptively (Supplementary Table S10); the interpretations they inform were not tested |
| Post hoc sensitivity | Waist-to-height ratio was not a prespecified predictor; three additional logistic regression | Same code, hyperparameter grid, folds and seeds as the frozen pipelines; |

| Item | Description | Handling |
| --- | --- | --- |
| analysis | pipelines (F0 plus waist-to-height ratio, alone, with VAT, and with VAT and body fat percentage) were fitted after validation scoring | refitting three frozen logistic pipelines reproduced their archived predictions to within $10^{-14}$; reported as supportive (Supplementary Table S12) and not used for model selection |
| Not executed | Standard five-component metabolic syndrome outcome; literature-based VAT thresholds; formal race and ethnicity interaction analyses | Listed as limitations |
| Pregnancy test | The urine pregnancy test file was not part of the data package | Exclusion relied on recorded pregnancy status and DXA eligibility |

#### Supplementary Methods S3. Survey-weighted sensitivity analysis

The fasting-subsample 2-year weight (WTSAF2YR) was applied to the fixed predictions of the frozen models in each cohort. Weighted AUC was computed as the weighted Mann–Whitney statistic (ties counted as one half), and the weighted Brier score as the weighted mean squared error. Weighted calibration-in-the-large and slope were obtained from weighted logistic recalibration models.

Design-based 95% CIs were obtained with a Rao–Wu rescaling bootstrap: in each masked variance stratum with $n$ pseudo-PSUs, $n-1$ PSUs were drawn with replacement and the weights of their members were multiplied by $n/(n-1)$ times the number of times the PSU was drawn (2000 replicates, seed 20260922). Both analysed samples contained all 15 strata with two PSUs each (at least 6 and 3 participants per PSU in development and validation), so no strata were collapsed. Paired increments used the same replicate weights for both models.

As a check, Taylor-linearisation standard errors (with-replacement PSU approximation) were computed for the weighted outcome prevalence, mean BMI and the weighted AUC increments, using linearised variables for the weighted Mann–Whitney statistic. For the weighted outcome prevalence, the bootstrap and linearisation standard errors were 0.040 and 0.040 in development and 0.029 and 0.029 in validation; for mean BMI they were 0.400 and 0.402, and 0.636 and 0.631. Values for the AUC increments are shown in Supplementary Table S5.

An earlier supplementary analysis of this archive had resampled all $n$ PSUs within each stratum with replacement and without rescaling. With two PSUs per stratum, the expected variance of that bootstrap is half of the unbiased design-based variance, so its intervals were too narrow by a factor of about $\sqrt{2}$; the corrected intervals were 1.35–1.59 times as wide.

The analysed samples are complete-case subsets of the fasting subsample; weighting corrects for unequal selection probabilities but not for the complete-case restriction, and the analysis was not a full domain analysis.

#### Supplementary Table S1. Characteristics by outcome status within each cohort

| Characteristic | Development without outcome (n=246) | Development with outcome (n=316) | SMD | Validation without outcome (n=194) | Validation with outcome (n=234) | SMD |
| --- | --- | --- | --- | --- | --- | --- |
| Age, years | 48.7 (5.6) | 50.3 (5.9) | 0.27 | 49.3 (5.6) | 49.8 (5.7) | 0.08 |
| Female sex | 151 (61.4) | 148 (46.8) | −0.30 | 100 (51.5) | 102 (43.6) | −0.16 |
| **Race and ethnicity** | | | | | | |
| Mexican American | 41 (16.7) | 52 (16.5) | −0.01 | 27 (13.9) | 38 (16.2) | 0.06 |
| Other Hispanic | 32 (13.0) | 57 (18.0) | 0.14 | 21 (10.8) | 28 (12.0) | 0.04 |
| Non-Hispanic White | 72 (29.3) | 95 (30.1) | 0.02 | 58 (29.9) | 65 (27.8) | −0.05 |
| Non-Hispanic Black | 62 (25.2) | 71 (22.5) | −0.06 | 33 (17.0) | 38 (16.2) | −0.02 |
| Non-Hispanic Asian | 32 (13.0) | 34 (10.8) | −0.07 | 43 (22.2) | 48 (20.5) | −0.04 |
| Other or multiracial | 7 (2.8) | 7 (2.2) | −0.04 | 12 (6.2) | 17 (7.3) | 0.04 |
| **Body size and composition** | | | | | | |
| BMI, $kg/m^2$ | 27.8 (6.1) | 31.8 (6.9) | 0.61 | 26.8 (5.3) | 30.6 (6.1) | 0.67 |
| Waist circumference, cm | 94.9 (14.4) | 106.2 (15.3) | 0.76 | 92.9 (13.4) | 103.2 (14.1) | 0.75 |
| Body fat, % | 34.2 (8.9) | 34.9 (7.9) | 0.08 | 32.9 (8.4) | 34.2 (7.7) | 0.16 |
| VAT mass, g | 486 (240) | 736 (290) | 0.94 | 465 (224) | 671 (261) | 0.85 |
| Trunk fat mass, kg | 12.6 (5.7) | 16.3 (6.4) | 0.62 | 12.0 (5.2) | 15.4 (5.7) | 0.63 |
| Total fat mass, kg | 26.7 (11.0) | 31.6 (12.0) | 0.43 | 25.1 (9.7) | 29.7 (10.8) | 0.45 |
| **Outcome components** | | | | | | |
| Elevated blood pressure | 42 (17.1) | 234 (74.1) | 1.39 | 24 (12.4) | 167 (71.4) | 1.49 |
| Elevated fasting glucose | 97 (39.4) | 275 (87.0) | 1.13 | 96 (49.5) | 218 (93.2) | 1.10 |
| Elevated triglycerides | 3 (1.2) | 142 (44.9) | 1.21 | 6 (3.1) | 115 (49.1) | 1.23 |
| Low HDL cholesterol | 13 (5.3) | 150 (47.5) | 1.09 | 12 (6.2) | 121 (51.7) | 1.16 |
| **Clinical measurements** | | | | | | |
| Systolic blood pressure, mmHg | 117.4 (14.1) | 132.1 (18.5) | 0.89 | 115.8 (14.6) | 129.2 (15.9) | 0.88 |
| Diastolic blood pressure, mmHg | 70.1 (8.6) | 75.6 (12.7) | 0.50 | 72.5 (9.2) | 79.3 (10.6) | 0.68 |
| Fasting glucose, mg/dL, median (IQR) | 98 (93–105) | 111 (102–127) | 0.59 | 99 (94–107) | 110 (103–125) | 0.51 |
| Triglycerides, mg/dL, median (IQR) | 74 (54–103) | 132 (89–196) | 0.94 | 74 (52–99) | 142 (95–203) | 0.66 |
| HDL cholesterol, mg/dL | 63.0 (15.0) | 47.3 (13.9) | −1.08 | 58.6 (14.2) | 46.7 (13.4) | −0.86 |

Values are unweighted mean (SD), median (IQR) or n (%). SMD compares participants with and without the outcome within each cohort (with minus without). Abbreviations as in Table 1.

#### Supplementary Table S2. Body composition by sex and outcome status

| Cohort, sex and measure | Without outcome mean (SD) | With outcome mean (SD) | SMD |
| --- | --- | --- | --- |
| **Development, men (n=263; with outcome 168, 63.9%)** | | | |
| Body fat, % | 25.8 (6.5) | 29.1 (5.3) | 0.57 |
| VAT mass, g | 498 (242) | 750 (288) | 0.95 |
| BMI, $kg/m^2$ | 26.8 (5.5) | 30.9 (6.1) | 0.71 |
| Waist circumference, cm | 95.2 (14.5) | 106.5 (14.9) | 0.76 |
| **Development, women (n=299; with outcome 148, 49.5%)** | | | |
| Body fat, % | 39.6 (5.3) | 41.5 (4.6) | 0.38 |
| VAT mass, g | 478 (240) | 720 (292) | 0.91 |
| BMI, $kg/m^2$ | 28.5 (6.4) | 32.8 (7.6) | 0.62 |
| Waist circumference, cm | 94.8 (14.3) | 106.0 (15.9) | 0.74 |
| **Temporal validation, men (n=226; with outcome 132, 58.4%)** | | | |
| Body fat, % | 26.7 (5.4) | 28.9 (5.0) | 0.41 |
| VAT mass, g | 494 (209) | 660 (239) | 0.74 |
| BMI, $kg/m^2$ | 26.7 (4.4) | 29.9 (5.0) | 0.69 |
| Waist circumference, cm | 95.3 (12.4) | 103.7 (11.9) | 0.69 |
| **Temporal validation, women (n=202; with outcome 102, 50.5%)** | | | |
| Body fat, % | 38.7 (6.3) | 41.1 (4.6) | 0.43 |
| VAT mass, g | 439 (235) | 686 (288) | 0.94 |
| BMI, $kg/m^2$ | 27.0 (6.0) | 31.6 (7.1) | 0.70 |
| Waist circumference, cm | 90.7 (14.1) | 102.6 (16.5) | 0.78 |

SMD compares participants with and without the outcome within each sex (with minus without). In the pooled cohorts, the SMD for body fat percentage was 0.08 in development and 0.16 in validation, because women had a higher body fat percentage but a lower outcome prevalence than men. VAT=visceral adipose tissue.

### Supplementary Table S3. Performance of all 30 configurations in the development and temporal validation cohorts

| Algorithm and feature set | Cohort | AUC (95% CI) | Average precision | Brier score (95% CI) | Log loss | CITL (95% CI) | Slope (95% CI) |
|---|---|---|---|---|---|---|---|
| **Logistic regression** | | | | | | | |
| F0: age, sex, BMI, waist | Development | 0.725 (0.682–0.767) | 0.752 | 0.209 (0.195–0.222) | 0.606 | 0.00 (−0.18 to 0.18) | 1.02 (0.78–1.26) |
| | Validation | 0.702 (0.651–0.750) | 0.714 | 0.218 (0.202–0.233) | 0.627 | 0.02 (−0.18 to 0.23) | 0.89 (0.63–1.15) |
| F1a: F0 + body fat % | Development | 0.724 (0.681–0.765) | 0.751 | 0.209 (0.196–0.223) | 0.607 | 0.00 (−0.19 to 0.18) | 1.00 (0.77–1.24) |
| | Validation | 0.704 (0.653–0.752) | 0.719 | 0.217 (0.202–0.231) | 0.624 | 0.03 (−0.18 to 0.23) | 0.99 (0.70–1.27) |
| F1b: F0 + VAT | Development | 0.755 (0.714–0.793) | 0.780 | 0.200 (0.188–0.213) | 0.586 | 0.00 (−0.18 to 0.18) | 1.20 (0.94–1.45) |
| | Validation | 0.744 (0.696–0.791) | 0.753 | 0.205 (0.189–0.221) | 0.602 | 0.05 (−0.16 to 0.26) | 1.03 (0.77–1.30) |
| F1c: F0 + body fat % + VAT | Development | 0.768 (0.728–0.805) | 0.803 | 0.194 (0.179–0.209) | 0.572 | 0.00 (−0.18 to 0.19) | 0.97 (0.77–1.17) |
| | Validation | 0.759 (0.713–0.805) | 0.774 | 0.202 (0.184–0.219) | 0.596 | 0.14 (−0.07 to 0.36) | 0.92 (0.69–1.16) |
| F1d: F0 + trunk fat | Development | 0.722 (0.678–0.763) | 0.753 | 0.212 (0.202–0.223) | 0.613 | 0.00 (−0.18 to 0.17) | 1.29 (0.98–1.61) |
| | Validation | 0.701 (0.651–0.750) | 0.718 | 0.217 (0.203–0.232) | 0.625 | 0.01 (−0.20 to 0.21) | 0.98 (0.69–1.26) |
| F2: VAT distribution | Development | 0.757 (0.717–0.796) | 0.775 | 0.199 (0.188–0.212) | 0.586 | 0.00 (−0.18 to 0.18) | 1.31 (1.03–1.58) |
| | Validation | 0.760 (0.715–0.805) | 0.769 | 0.203 (0.190–0.215) | 0.594 | −0.02 (−0.22 to 0.18) | 1.52 (1.15–1.88) |
| F3: log VAT | Development | 0.752 (0.711–0.790) | 0.780 | 0.201 (0.191–0.212) | 0.589 | 0.00 (−0.17 to 0.18) | 1.45 (1.15–1.76) |
| | Validation | 0.747 (0.699–0.794) | 0.751 | 0.204 (0.187–0.220) | 0.597 | 0.03 (−0.18 to 0.24) | 0.99 (0.74–1.25) |
| F3: VAT spline | Development | 0.754 (0.712–0.792) | 0.778 | 0.202 (0.190–0.214) | 0.591 | 0.00 (−0.18 to 0.18) | 1.24 (0.97–1.52) |
| | Validation | 0.741 (0.694–0.789) | 0.752 | 0.211 (0.198–0.223) | 0.613 | 0.04 (−0.16 to 0.24) | 1.44 (1.05–1.83) |
| VAT × sex | Development | 0.755 (0.714–0.793) | 0.781 | 0.200 (0.188–0.213) | 0.587 | 0.00 (−0.18 to 0.18) | 1.20 (0.94–1.45) |
| | Validation | 0.744 (0.696–0.791) | 0.753 | 0.205 (0.189–0.221) | 0.602 | 0.05 (−0.15 to 0.26) | 1.03 (0.77–1.30) |
| VAT × BMI | Development | 0.760 (0.719–0.798) | 0.788 | 0.196 (0.183–0.211) | 0.576 | 0.00 (−0.18 to 0.19) | 1.08 (0.86–1.30) |
| | Validation | 0.745 (0.696–0.792) | 0.745 | 0.205 (0.187–0.223) | 0.600 | 0.06 (−0.16 to 0.27) | 0.90 (0.67–1.13) |
| **Elastic-net** | | | | | | | |
| F0: age, sex, BMI, waist | Development | 0.726 (0.682–0.767) | 0.750 | 0.209 (0.197–0.222) | 0.607 | 0.00 (−0.18 to 0.17) | 1.08 (0.83–1.34) |
| | Validation | 0.702 (0.651–0.750) | 0.715 | 0.217 (0.202–0.233) | 0.626 | 0.02 (−0.18 to 0.23) | 0.91 (0.64–1.17) |
| F1a: F0 + body fat % | Development | 0.723 (0.679–0.764) | 0.748 | 0.210 (0.197–0.223) | 0.609 | 0.00 (−0.18 to 0.18) | 1.02 (0.78–1.27) |
| | Validation | 0.706 (0.656–0.754) | 0.721 | 0.216 (0.201–0.232) | 0.624 | 0.05 (−0.16 to 0.25) | 0.90 (0.64–1.16) |
| F1b: F0 + VAT | Development | 0.760 (0.719–0.798) | 0.783 | 0.198 (0.186–0.211) | 0.582 | 0.00 (−0.19 to 0.18) | 1.17 (0.92–1.42) |
| | Validation | 0.747 (0.699–0.795) | 0.755 | 0.205 (0.189–0.220) | 0.600 | 0.05 (−0.15 to 0.26) | 1.10 (0.81–1.38) |
| F1c: F0 + body fat % + VAT | Development | 0.768 (0.728–0.806) | 0.803 | 0.194 (0.179–0.209) | 0.571 | 0.00 (−0.18 to 0.19) | 0.97 (0.77–1.18) |

| Algorithm and feature set | Cohort | AUC (95% CI) | Average precision | Brier score (95% CI) | Log loss | CITL (95% CI) | Slope (95% CI) |
|---|---|---|---|---|---|---|---|
| | Validation | 0.759 (0.713–0.805) | 0.773 | 0.201 (0.184–0.219) | 0.595 | 0.14 (−0.07 to 0.35) | 0.93 (0.70–1.17) |
| F1d: F0 + trunk fat | Development | 0.728 (0.683–0.769) | 0.752 | 0.209 (0.196–0.222) | 0.607 | 0.00 (−0.18 to 0.18) | 1.07 (0.82–1.32) |
| | Validation | 0.702 (0.651–0.750) | 0.718 | 0.217 (0.203–0.232) | 0.625 | 0.01 (−0.20 to 0.21) | 0.99 (0.70–1.28) |
| F2: VAT distribution | Development | 0.755 (0.713–0.793) | 0.775 | 0.199 (0.186–0.213) | 0.584 | 0.00 (−0.18 to 0.18) | 1.12 (0.88–1.36) |
| | Validation | 0.763 (0.718–0.809) | 0.773 | 0.204 (0.193–0.215) | 0.597 | −0.02 (−0.22 to 0.18) | 1.73 (1.32–2.14) |
| F3: log VAT | Development | 0.760 (0.720–0.798) | 0.780 | 0.196 (0.183–0.209) | 0.575 | −0.01 (−0.19 to 0.18) | 1.17 (0.93–1.41) |
| | Validation | 0.749 (0.701–0.797) | 0.754 | 0.203 (0.188–0.219) | 0.595 | 0.03 (−0.17 to 0.24) | 1.04 (0.78–1.31) |
| F3: VAT spline | Development | 0.759 (0.718–0.797) | 0.781 | 0.198 (0.186–0.212) | 0.583 | 0.00 (−0.18 to 0.18) | 1.15 (0.91–1.40) |
| | Validation | 0.744 (0.695–0.792) | 0.758 | 0.212 (0.201–0.223) | 0.615 | 0.03 (−0.16 to 0.23) | 1.67 (1.22–2.12) |
| VAT × sex | Development | 0.761 (0.719–0.798) | 0.782 | 0.198 (0.185–0.211) | 0.582 | −0.01 (−0.19 to 0.18) | 1.14 (0.90–1.38) |
| | Validation | 0.747 (0.699–0.795) | 0.755 | 0.205 (0.189–0.220) | 0.600 | 0.05 (−0.15 to 0.26) | 1.10 (0.81–1.38) |
| VAT × BMI | Development | 0.760 (0.720–0.798) | 0.787 | 0.197 (0.184–0.210) | 0.577 | −0.01 (−0.19 to 0.17) | 1.14 (0.90–1.37) |
| | Validation | 0.745 (0.697–0.792) | 0.745 | 0.205 (0.187–0.222) | 0.600 | 0.06 (−0.16 to 0.27) | 0.90 (0.67–1.13) |
| **XGBoost** | | | | | | | |
| F0: age, sex, BMI, waist | Development | 0.692 (0.647–0.736) | 0.714 | 0.219 (0.206–0.234) | 0.631 | 0.01 (−0.18 to 0.19) | 0.84 (0.62–1.07) |
| | Validation | 0.697 (0.647–0.747) | 0.699 | 0.215 (0.201–0.228) | 0.621 | −0.01 (−0.21 to 0.20) | 1.11 (0.81–1.42) |
| F1a: F0 + body fat % | Development | 0.709 (0.668–0.752) | 0.747 | 0.214 (0.201–0.227) | 0.616 | −0.01 (−0.19 to 0.17) | 0.97 (0.74–1.20) |
| | Validation | 0.718 (0.669–0.767) | 0.714 | 0.213 (0.196–0.230) | 0.618 | −0.01 (−0.22 to 0.20) | 0.87 (0.63–1.10) |
| F1b: F0 + VAT | Development | 0.736 (0.694–0.776) | 0.743 | 0.202 (0.189–0.216) | 0.591 | 0.00 (−0.18 to 0.18) | 1.08 (0.85–1.31) |
| | Validation | 0.738 (0.689–0.786) | 0.742 | 0.205 (0.190–0.220) | 0.596 | 0.03 (−0.17 to 0.24) | 1.16 (0.87–1.46) |
| F1c: F0 + body fat % + VAT | Development | 0.746 (0.705–0.786) | 0.768 | 0.200 (0.187–0.213) | 0.584 | 0.00 (−0.18 to 0.18) | 1.12 (0.89–1.36) |
| | Validation | 0.749 (0.700–0.795) | 0.747 | 0.203 (0.187–0.218) | 0.592 | 0.04 (−0.16 to 0.25) | 1.10 (0.83–1.36) |
| F1d: F0 + trunk fat | Development | 0.694 (0.649–0.736) | 0.701 | 0.217 (0.205–0.230) | 0.626 | 0.00 (−0.18 to 0.18) | 0.99 (0.73–1.24) |
| | Validation | 0.695 (0.645–0.745) | 0.693 | 0.216 (0.202–0.230) | 0.623 | 0.00 (−0.21 to 0.20) | 1.10 (0.79–1.40) |
| F2: VAT distribution | Development | 0.726 (0.682–0.766) | 0.752 | 0.209 (0.195–0.224) | 0.605 | 0.01 (−0.17 to 0.19) | 0.95 (0.74–1.17) |
| | Validation | 0.750 (0.704–0.797) | 0.768 | 0.201 (0.185–0.217) | 0.588 | 0.02 (−0.19 to 0.22) | 1.15 (0.88–1.42) |
| F3: log VAT | Development | 0.736 (0.694–0.776) | 0.743 | 0.202 (0.189–0.216) | 0.591 | 0.00 (−0.18 to 0.18) | 1.08 (0.85–1.31) |
| | Validation | 0.738 (0.689–0.786) | 0.742 | 0.205 (0.190–0.220) | 0.596 | 0.03 (−0.17 to 0.24) | 1.16 (0.87–1.46) |
| F3: VAT spline | Development | 0.737 (0.694–0.778) | 0.737 | 0.201 (0.188–0.215) | 0.588 | 0.00 (−0.18 to 0.19) | 1.09 (0.86–1.32) |
| | Validation | 0.735 (0.686–0.783) | 0.741 | 0.205 (0.190–0.220) | 0.597 | 0.04 (−0.17 to 0.24) | 1.14 (0.85–1.43) |
| VAT × sex | Development | 0.746 (0.704–0.786) | 0.751 | 0.199 (0.186–0.212) | 0.584 | 0.00 (−0.18 to 0.18) | 1.15 (0.91–1.39) |

| **Algorithm and feature set** | **Cohort** | **AUC (95% CI)** | **Average precision** | **Brier score (95% CI)** | **Log loss** | **CITL (95% CI)** | **Slope (95% CI)** |
| --- | --- | --- | --- | --- | --- | --- | --- |
| | Validation | 0.736 (0.687–0.785) | 0.742 | 0.205 (0.190–0.220) | 0.598 | 0.02 (−0.19 to 0.23) | 1.14 (0.85–1.43) |
| VAT × BMI | Development | 0.738 (0.694–0.778) | 0.740 | 0.201 (0.188–0.215) | 0.588 | 0.00 (−0.18 to 0.19) | 1.10 (0.87–1.34) |
| | Validation | 0.737 (0.687–0.784) | 0.743 | 0.205 (0.190–0.220) | 0.596 | 0.03 (−0.17 to 0.24) | 1.15 (0.86–1.44) |

Development values are from out-of-fold predictions (n=562); validation values from frozen models scored once (n=428). 95% CIs for AUC and Brier score from 2000 outcome-stratified bootstrap resamples; Wald CIs for CITL and slope. Distribution: VAT residualised on BMI plus the trunk-to-total fat ratio; spline: restricted cubic spline of VAT with knots at the 5th, 35th, 65th and 95th percentiles. XGBoost predictions of the log-VAT and VAT branches were identical. CITL=calibration-in-the-large.

### Supplementary Table S4. Paired increments for all comparisons, algorithms and cohorts

| Comparison | Cohort | ΔAUC (95% CI) | Brier reduction (95% CI) |
| --- | --- | --- | --- |
| **Logistic regression** | | | |
| F1a vs F0 | Development | −0.0013 (−0.0095 to 0.0067) | −0.0005 (−0.0032 to 0.0022) |
| | Validation | 0.0023 (−0.0070 to 0.0112) | 0.0010 (−0.0018 to 0.0038) |
| F1b vs F0 | Development | 0.0296 (0.0088–0.0502) | 0.0085 (0.0025–0.0143) |
| | Validation | 0.0425 (0.0185–0.0667) | 0.0122 (0.0051–0.0192) |
| F1c vs F0 | Development | 0.0427 (0.0178–0.0692) | 0.0145 (0.0053–0.0236) |
| | Validation | 0.0569 (0.0276–0.0882) | 0.0161 (0.0058–0.0266) |
| F1d vs F0 | Development | −0.0036 (−0.0124 to 0.0045) | −0.0036 (−0.0073 to 0.0000) |
| | Validation | −0.0002 (−0.0066 to 0.0060) | 0.0004 (−0.0017 to 0.0025) |
| F2 vs F0 | Development | 0.0320 (0.0074–0.0580) | 0.0091 (0.0015–0.0169) |
| | Validation | 0.0586 (0.0331–0.0852) | 0.0148 (0.0070–0.0224) |
| F3 log vs F0 | Development | 0.0270 (0.0057–0.0475) | 0.0073 (0.0009–0.0138) |
| | Validation | 0.0450 (0.0196–0.0708) | 0.0137 (0.0053–0.0217) |
| F3 spline vs F0 | Development | 0.0288 (0.0074–0.0500) | 0.0067 (0.0001–0.0132) |
| | Validation | 0.0398 (0.0186–0.0619) | 0.0069 (−0.0001 to 0.0141) |
| VAT × sex vs F0 | Development | 0.0295 (0.0086–0.0501) | 0.0085 (0.0024–0.0144) |
| | Validation | 0.0427 (0.0186–0.0670) | 0.0122 (0.0051–0.0192) |
| VAT × BMI vs F0 | Development | 0.0350 (0.0130–0.0569) | 0.0123 (0.0052–0.0193) |
| | Validation | 0.0433 (0.0155–0.0711) | 0.0126 (0.0034–0.0215) |
| F1c vs F1b | Development | 0.0131 (−0.0017 to 0.0284) | 0.0060 (0.0000 to 0.0117) |
| | Validation | 0.0144 (−0.0047 to 0.0345) | 0.0039 (−0.0029 to 0.0107) |
| F3 spline vs F1b | Development | −0.0008 (−0.0064 to 0.0047) | −0.0019 (−0.0040 to 0.0003) |
| | Validation | −0.0027 (−0.0092 to 0.0033) | −0.0053 (−0.0097 to −0.0010) |
| F2 vs F1c | Development | −0.0107 (−0.0270 to 0.0057) | −0.0054 (−0.0115 to 0.0010) |
| | Validation | 0.0016 (−0.0207 to 0.0246) | −0.0013 (−0.0101 to 0.0078) |
| **Elastic-net** | | | |
| F1a vs F0 | Development | −0.0032 (−0.0121 to 0.0052) | −0.0007 (−0.0034 to 0.0018) |
| | Validation | 0.0041 (−0.0057 to 0.0142) | 0.0010 (−0.0019 to 0.0040) |
| F1b vs F0 | Development | 0.0343 (0.0109–0.0564) | 0.0109 (0.0043–0.0173) |
| | Validation | 0.0451 (0.0189–0.0714) | 0.0124 (0.0049–0.0199) |
| F1c vs F0 | Development | 0.0425 (0.0173–0.0692) | 0.0150 (0.0061–0.0239) |
| | Validation | 0.0571 (0.0276–0.0884) | 0.0161 (0.0060–0.0263) |
| F1d vs F0 | Development | 0.0021 (−0.0027 to 0.0067) | 0.0004 (−0.0010 to 0.0018) |
| | Validation | 0.0002 (−0.0049 to 0.0050) | 0.0003 (−0.0014 to 0.0020) |
| F2 vs F0 | Development | 0.0288 (0.0022–0.0558) | 0.0101 (0.0021–0.0184) |
| | Validation | 0.0614 (0.0340–0.0896) | 0.0133 (0.0051–0.0216) |
| F3 log vs F0 | Development | 0.0345 (0.0101–0.0580) | 0.0132 (0.0061–0.0201) |
| | Validation | 0.0472 (0.0190–0.0749) | 0.0141 (0.0053–0.0227) |
| F3 spline vs F0 | Development | 0.0328 (0.0096–0.0551) | 0.0106 (0.0039–0.0171) |
| | Validation | 0.0423 (0.0189–0.0652) | 0.0054 (−0.0021 to 0.0133) |
| VAT × sex vs F0 | Development | 0.0349 (0.0114–0.0576) | 0.0113 (0.0046–0.0180) |
| | Validation | 0.0451 (0.0189–0.0714) | 0.0124 (0.0049–0.0199) |
| VAT × BMI vs F0 | Development | 0.0341 (0.0103–0.0567) | 0.0125 (0.0054–0.0194) |
| | Validation | 0.0436 (0.0162–0.0710) | 0.0125 (0.0033–0.0213) |

| Comparison | Cohort | ΔAUC (95% CI) | Brier reduction (95% CI) |
| --- | --- | --- | --- |
| F1c vs F1b | Development | 0.0082 (−0.0061 to 0.0228) | 0.0041 (−0.0016 to 0.0096) |
| | Validation | 0.0119 (−0.0069 to 0.0317) | 0.0037 (−0.0031 to 0.0103) |
| F3 spline vs F1b | Development | −0.0015 (−0.0034 to 0.0001) | −0.0003 (−0.0008 to 0.0002) |
| | Validation | −0.0028 (−0.0106 to 0.0044) | −0.0070 (−0.0119 to −0.0022) |
| F2 vs F1c | Development | −0.0137 (−0.0310 to 0.0036) | −0.0049 (−0.0113 to 0.0016) |
| | Validation | 0.0044 (−0.0177 to 0.0274) | −0.0028 (−0.0120 to 0.0064) |
| **XGBoost** | | | |
| F1a vs F0 | Development | 0.0177 (0.0028–0.0338) | 0.0055 (0.0011–0.0103) |
| | Validation | 0.0212 (0.0009–0.0414) | 0.0027 (−0.0047 to 0.0098) |
| F1b vs F0 | Development | 0.0446 (0.0141–0.0756) | 0.0171 (0.0072–0.0269) |
| | Validation | 0.0408 (0.0080–0.0750) | 0.0107 (0.0004–0.0208) |
| F1c vs F0 | Development | 0.0545 (0.0234–0.0871) | 0.0196 (0.0098–0.0298) |
| | Validation | 0.0515 (0.0190–0.0857) | 0.0128 (0.0033–0.0226) |
| F1d vs F0 | Development | 0.0020 (−0.0104 to 0.0146) | 0.0016 (−0.0020 to 0.0053) |
| | Validation | −0.0019 (−0.0108 to 0.0066) | −0.0007 (−0.0024 to 0.0010) |
| F2 vs F0 | Development | 0.0339 (−0.0009 to 0.0672) | 0.0105 (−0.0003 to 0.0205) |
| | Validation | 0.0528 (0.0208–0.0851) | 0.0140 (0.0046–0.0237) |
| F3 log vs F0 | Development | 0.0446 (0.0141–0.0756) | 0.0171 (0.0072–0.0269) |
| | Validation | 0.0408 (0.0080–0.0750) | 0.0107 (0.0004–0.0208) |
| F3 spline vs F0 | Development | 0.0453 (0.0127–0.0778) | 0.0182 (0.0079–0.0288) |
| | Validation | 0.0383 (0.0042–0.0730) | 0.0104 (−0.0001 to 0.0209) |
| VAT × sex vs F0 | Development | 0.0548 (0.0227–0.0875) | 0.0205 (0.0102–0.0312) |
| | Validation | 0.0391 (0.0044–0.0740) | 0.0102 (−0.0005 to 0.0206) |
| VAT × BMI vs F0 | Development | 0.0462 (0.0150–0.0781) | 0.0185 (0.0084–0.0288) |
| | Validation | 0.0395 (0.0061–0.0744) | 0.0107 (0.0002–0.0210) |
| F1c vs F1b | Development | 0.0099 (−0.0036 to 0.0239) | 0.0025 (−0.0009 to 0.0063) |
| | Validation | 0.0107 (−0.0053 to 0.0269) | 0.0021 (−0.0031 to 0.0073) |
| F3 spline vs F1b | Development | 0.0007 (−0.0075 to 0.0085) | 0.0012 (−0.0010 to 0.0033) |
| | Validation | −0.0026 (−0.0054 to 0.0001) | −0.0003 (−0.0014 to 0.0007) |
| F2 vs F1c | Development | −0.0205 (−0.0438 to 0.0016) | −0.0091 (−0.0171 to −0.0014) |
| | Validation | 0.0013 (−0.0248 to 0.0249) | 0.0012 (−0.0072 to 0.0090) |

ΔAUC is the extended minus the reference model; Brier reduction is the reference minus the extended model (positive values indicate improvement). 95% CIs from 2000 outcome-stratified paired bootstrap resamples of fixed predictions. The four comparisons with logistic regression in Table 3 were primary; all others are supportive or exploratory. No adjustment for multiplicity.

### Supplementary Table S5. Survey-weighted sensitivity analysis

(a) Weighted performance

| Model (logistic regression unless stated) | Cohort | Unweighted AUC | Weighted AUC (95% CI) | Weighted Brier (95% CI) | Weighted CITL | Weighted slope |
|---|---|---|---|---|---|---|
| F0 | Development | 0.725 | 0.751 (0.690–0.808) | 0.203 (0.185–0.221) | −0.09 | 1.16 |
| | Validation | 0.702 | 0.701 (0.580–0.794) | 0.222 (0.189–0.261) | −0.16 | 0.80 |
| F1a | Development | 0.724 | 0.754 (0.691–0.810) | 0.202 (0.184–0.219) | −0.10 | 1.18 |
| | Validation | 0.704 | 0.694 (0.570–0.787) | 0.223 (0.193–0.260) | −0.15 | 0.88 |
| F1b | Development | 0.755 | 0.783 (0.723–0.839) | 0.192 (0.172–0.211) | −0.12 | 1.32 |
| | Validation | 0.744 | 0.742 (0.623–0.835) | 0.209 (0.174–0.250) | −0.10 | 0.90 |
| F1c | Development | 0.768 | 0.804 (0.746–0.851) | 0.181 (0.161–0.202) | −0.17 | 1.12 |
| | Validation | 0.759 | 0.756 (0.644–0.835) | 0.205 (0.172–0.248) | −0.05 | 0.82 |
| F1c, elastic-net | Development | 0.768 | 0.804 (0.744–0.852) | 0.181 (0.160–0.202) | −0.16 | 1.12 |
| | Validation | 0.759 | 0.758 (0.646–0.840) | 0.204 (0.171–0.248) | −0.05 | 0.83 |
| F2: VAT distribution | Development | 0.757 | 0.787 (0.729–0.837) | 0.192 (0.174–0.210) | −0.12 | 1.43 |
| | Validation | 0.760 | 0.776 (0.670–0.863) | 0.202 (0.174–0.236) | −0.15 | 1.45 |

(b) Weighted paired increments

| Comparison (logistic regression) | Cohort | Weighted ΔAUC (Rao–Wu 95% CI) | Earlier unscaled 95% CI | SE: bootstrap / linearisation | Weighted Brier reduction (95% CI) |
|---|---|---|---|---|---|
| F1a vs F0 | Development | 0.0030 (−0.0089 to 0.0117) | −0.0050 to 0.0093 | 0.0053 / 0.0050 | 0.0009 (−0.0018 to 0.0038) |
| | Validation | −0.0062 (−0.0244 to 0.0089) | −0.0168 to 0.0042 | 0.0084 / 0.0078 | −0.0008 (−0.0053 to 0.0036) |
| F1b vs F0 | Development | 0.0325 (0.0118–0.0543) | 0.0180–0.0474 | 0.0107 / 0.0103 | 0.0109 (0.0043–0.0173) |
| | Validation | 0.0418 (0.0142–0.0763) | 0.0213–0.0639 | 0.0158 / 0.0152 | 0.0134 (0.0055–0.0220) |
| F1c vs F0 | Development | 0.0537 (0.0266–0.0758) | 0.0356–0.0701 | 0.0125 / 0.0120 | 0.0217 (0.0135–0.0289) |
| | Validation | 0.0550 (0.0268–0.0849) | 0.0367–0.0753 | 0.0149 / 0.0139 | 0.0173 (0.0067–0.0255) |
| F1c vs F1b | Development | 0.0212 (−0.0001 to 0.0425) | 0.0053–0.0353 | 0.0113 / 0.0107 | 0.0108 (0.0026–0.0181) |
| | Validation | 0.0132 (−0.0208 to 0.0511) | −0.0089 to 0.0385 | 0.0182 / 0.0173 | 0.0039 (−0.0077 to 0.0131) |
| F2 vs F1c | Development | −0.0179 (−0.0373 to 0.0002) | −0.0318 to −0.0040 | 0.0101 / 0.0098 | −0.0104 (−0.0179 to −0.0023) |
| | Validation | 0.0206 (−0.0084 to 0.0532) | −0.0009 to 0.0418 | 0.0159 / 0.0155 | 0.0026 (−0.0092 to 0.0177) |

Weights: fasting-subsample 2-year weights (WTSAF2YR). Rao–Wu 95% CIs from 2000 replicates resampling pseudo-PSUs within masked variance strata (Supplementary Methods S3). 'Earlier unscaled 95% CI' is from the previous supplementary analysis, which resampled all PSUs without rescaling and underestimated the variance. SE=standard error. Survey-weighted outcome prevalence: 53.6% (95% CI 46.1–61.8) in development and 51.3% (46.5–57.5) in validation.

#### Supplementary Table S6. Performance of logistic regression F0 and F1c by race and ethnicity

| Race and ethnicity | Cohort | n (with outcome) | AUC, F0 | AUC, F1c | ΔAUC (95% CI) |
| --- | --- | --- | --- | --- | --- |
| Mexican American | Development | 93 (52) | 0.587 | 0.616 | 0.030 (−0.030 to 0.088) |
| | Validation | 65 (38) | 0.670 | 0.751 | 0.082 (0.004–0.166) |
| Other Hispanic | Development | 89 (57) | 0.787 | 0.805 | 0.018 (−0.033 to 0.067) |
| | Validation | 49 (28) | 0.690 | 0.755 | 0.065 (−0.020 to 0.161) |
| Non-Hispanic White | Development | 167 (95) | 0.737 | 0.799 | 0.062 (0.025–0.102) |
| | Validation | 123 (65) | 0.754 | 0.826 | 0.072 (0.027–0.119) |
| Non-Hispanic Black | Development | 133 (71) | 0.777 | 0.807 | 0.030 (−0.023 to 0.083) |
| | Validation | 71 (38) | 0.644 | 0.719 | 0.075 (−0.014 to 0.179) |
| Non-Hispanic Asian | Development | 66 (34) | 0.725 | 0.767 | 0.041 (−0.038 to 0.119) |
| | Validation | 91 (48) | 0.709 | 0.716 | 0.006 (−0.073 to 0.083) |
| Other or multiracial | Development | 14 (7) | 0.694 | 0.837 | 0.143 (−0.121 to 0.458) |
| | Validation | 29 (17) | 0.730 | 0.750 | 0.020 (−0.111 to 0.157) |

Frozen models evaluated within NHANES race and ethnicity groups (no subgroup-specific fitting). 95% CIs from 2000 participant bootstrap resamples (not stratified; seed 20260919), as in the archived analysis, which these values reproduce exactly. No formal interaction test was performed; the smallest group had 14 participants.

#### Supplementary Table S7. Hyperparameters of the frozen pipelines

Search spaces (tuned by inner four-fold cross-validation with AUC as the criterion): logistic regression C in {0.01, 0.1, 1, 10, 100} (L2 penalty, lbfgs solver); elastic-net C in {0.01, 0.1, 1, 10, 100} and L1 ratio in {0.1, 0.5, 0.9} (saga solver); XGBoost eight random draws from max_depth {2, 3}, learning_rate {0.03, 0.08}, n_estimators {100, 250}, subsample {0.75, 1}, colsample_bytree {0.75, 1}, reg_alpha {0, 0.1}, reg_lambda {1, 5} and min_child_weight {3, 10}.

| Feature set | Algorithm | Inner-CV AUC | Hyperparameters of the frozen pipeline |
| --- | --- | --- | --- |
| F0 | Logistic regression | 0.725 | C=10 |
| F0 | Elastic-net | 0.727 | C=1; l1_ratio=0.5 |
| F0 | XGBoost | 0.684 | colsample_bytree=1.0; learning_rate=0.03; max_depth=2; min_child_weight=3; n_estimators=100; reg_alpha=0.1; reg_lambda=5; subsample=1.0 |
| F1a | Logistic regression | 0.725 | C=0.1 |
| F1a | Elastic-net | 0.725 | C=1; l1_ratio=0.9 |
| F1a | XGBoost | 0.692 | colsample_bytree=0.75; learning_rate=0.08; max_depth=2; min_child_weight=10; n_estimators=100; reg_alpha=0.1; reg_lambda=1; subsample=0.75 |
| F1b | Logistic regression | 0.760 | C=0.1 |
| F1b | Elastic-net | 0.760 | C=0.1; l1_ratio=0.5 |
| F1b | XGBoost | 0.740 | colsample_bytree=1.0; learning_rate=0.03; max_depth=2; min_child_weight=3; n_estimators=100; reg_alpha=0.1; reg_lambda=5; subsample=1.0 |
| F1c | Logistic regression | 0.770 | C=1 |
| F1c | Elastic-net | 0.771 | C=1; l1_ratio=0.9 |
| F1c | XGBoost | 0.749 | colsample_bytree=0.75; learning_rate=0.03; max_depth=3; min_child_weight=3; n_estimators=100; reg_alpha=0.1; reg_lambda=5; subsample=0.75 |
| F1d | Logistic regression | 0.726 | C=0.1 |
| F1d | Elastic-net | 0.726 | C=0.1; l1_ratio=0.1 |
| F1d | XGBoost | 0.683 | colsample_bytree=1.0; learning_rate=0.03; max_depth=2; min_child_weight=3; n_estimators=100; reg_alpha=0.1; reg_lambda=5; subsample=1.0 |
| F2 | Logistic regression | 0.765 | C=0.01 |
| F2 | Elastic-net | 0.763 | C=0.01; l1_ratio=0.1 |
| F2 | XGBoost | 0.735 | colsample_bytree=0.75; learning_rate=0.03; max_depth=3; min_child_weight=3; n_estimators=100; reg_alpha=0.1; reg_lambda=5; subsample=0.75 |
| F3 log | Logistic regression | 0.761 | C=0.1 |

| Feature set | Algorithm | Inner-CV AUC | Hyperparameters of the frozen pipeline |
| --- | --- | --- | --- |
| F3 log | Elastic-net | 0.761 | C=0.1; l1_ratio=0.5 |
| F3 log | XGBoost | 0.740 | colsample_bytree=1.0; learning_rate=0.03; max_depth=2; min_child_weight=3; n_estimators=100; reg_alpha=0.1; reg_lambda=5; subsample=1.0 |
| F3 spline | Logistic regression | 0.761 | C=0.01 |
| F3 spline | Elastic-net | 0.761 | C=0.01; l1_ratio=0.1 |
| F3 spline | XGBoost | 0.740 | colsample_bytree=1.0; learning_rate=0.03; max_depth=2; min_child_weight=3; n_estimators=100; reg_alpha=0.1; reg_lambda=5; subsample=1.0 |
| VAT × sex | Logistic regression | 0.759 | C=0.1 |
| VAT × sex | Elastic-net | 0.760 | C=0.1; l1_ratio=0.5 |
| VAT × sex | XGBoost | 0.744 | colsample_bytree=1.0; learning_rate=0.03; max_depth=2; min_child_weight=3; n_estimators=100; reg_alpha=0.1; reg_lambda=5; subsample=1.0 |
| VAT × BMI | Logistic regression | 0.763 | C=1 |
| VAT × BMI | Elastic-net | 0.762 | C=1; l1_ratio=0.1 |
| VAT × BMI | XGBoost | 0.740 | colsample_bytree=1.0; learning_rate=0.03; max_depth=2; min_child_weight=3; n_estimators=100; reg_alpha=0.1; reg_lambda=5; subsample=1.0 |

Inner-CV AUC is the mean AUC of the selected candidate across the four inner folds of the final fit on all development participants. Every pipeline includes training-fold median imputation, derived-feature construction and standardisation.

### Supplementary Table S8. TRIPOD+AI checklist

| Item | Topic | Where reported |
| --- | --- | --- |
| 1 | Title | Title page |
| 2 | Abstract | Structured abstract |
| 3a | Background: healthcare context and rationale | Introduction, paragraphs 1–3 |
| 3b | Target population and intended purpose | Introduction, paragraph 4; Section 2.1 (concurrent risk stratification in adults aged 40–59 years) |
| 3c | Known health inequalities | Table 1 (race and ethnicity); Section 3.7; Supplementary Table S6 |
| 4 | Objectives | Introduction, paragraph 4 |
| 5a | Sources of data | Section 2.1 |
| 5b | Dates of data collection | Section 2.1 (NHANES 2015–2016 and 2017–2018 survey cycles) |
| 6a | Study setting | Section 2.1 (US general population survey) |
| 6b | Eligibility criteria | Section 2.2; Fig. 1A |
| 6c | Treatments | Section 2.3 (medication use contributes to outcome components and is excluded from predictors) |
| 7 | Data preparation | Sections 2.4–2.5; Supplementary Methods S1 |
| 8a | Outcome definition | Section 2.3 |
| 8b | Subjective outcome assessment | Not applicable (examination and laboratory measurements; questionnaire items counted only if answered yes) |
| 8c | Blinding of outcome assessment | Outcome derived from survey measurements recorded independently of the models |
| 9a | Choice of initial predictors | Introduction, paragraph 3; Section 2.4 |
| 9b | Predictor definitions | Section 2.4; Supplementary Methods S1 |
| 9c | Subjective predictor assessment | Not applicable |
| 10 | Sample size | Section 2.2 (all eligible participants); Discussion, limitations |
| 11 | Missing data | Sections 2.2 and 2.5 (complete-case eligibility; training-fold median imputation in pipelines) |
| 12a | Data use | Sections 2.5–2.6 |
| 12b | Predictor handling | Sections 2.4–2.5 |
| 12c | Model type and building steps | Section 2.5; Supplementary Table S7 |
| 12d | Heterogeneity | Not assessed across clusters; fold-to-fold coefficient variation in Section 3.6 |
| 12e | Performance measures | Section 2.7 |
| 12f | Model updating | None; predictions were not recalibrated (Section 2.6) |
| 12g | Calculation of predictions in evaluation | Section 2.6 (frozen pipelines applied once) |
| 13 | Class imbalance | Section 2.5 (no class-imbalance methods) |
| 14 | Fairness | Section 3.7; Supplementary Table S6 (descriptive; no interaction testing) |
| 15 | Model output | Section 2.5 (predicted probabilities) |
| 16 | Training versus evaluation data | Section 3.1; Table 1 (standardised mean differences) |
| 17 | Ethical approval | Section 2.10 |
| 18a | Funding | Declarations |
| 18b | Conflicts of interest | Declarations |
| 18c | Protocol | Section 2.1 (analysis specification stored with the code) |
| 18d | Registration | Section 2.1 (not registered) |
| 18e | Data sharing | Data availability statement |
| 18f | Code sharing | Data availability statement |
| 19 | Patient and public involvement | Section 2.10 (none) |
| 20a | Participant flow | Section 3.1; Fig. 1A |
| 20b | Participant characteristics | Table 1; Supplementary Tables S1–S2 |
| 20c | Comparison of development and evaluation data | Table 1 (standardised mean differences) |
| 21 | Participants and events in each analysis | Fig. 1A; Table 2 |
| 22 | Full model specification | Section 2.4; Supplementary Table S7; frozen pipelines available (Data availability) |

| Item | Topic | Where reported |
| --- | --- | --- |
| 23a | Performance with confidence intervals | Tables 2–3; Supplementary Tables S3–S5 and S9 |
| 23b | Heterogeneity in performance | Section 3.7; Supplementary Table S6 |
| 24 | Model updating results | Not applicable (no updating) |
| 25 | Interpretation | Discussion |
| 26 | Limitations | Discussion, limitations |
| 27a | Handling of poor-quality or unavailable input data | Not applicable (research models, not intended for clinical deployment) |
| 27b | User interaction | Not applicable |
| 27c | Next steps for research | Discussion; Conclusions |

Checklist items from Collins et al., BMJ 2024;385:e078378. Section numbers refer to the main manuscript.

### Supplementary Table S9. Integrated discrimination improvement and net reclassification improvement (post hoc)

(a) IDI and continuous NRI, all algorithms

| Comparison | Cohort | IDI (95% CI) | Continuous NRI (95% CI) | Continuous NRI, with outcome (95% CI) | Continuous NRI, without outcome (95% CI) |
| --- | --- | --- | --- | --- | --- |
| **Logistic regression** | | | | | |
| F1a vs F0 | Development | 0.0003 (−0.0055 to 0.0060) | 0.139 (−0.024 to 0.297) | 0.082 (−0.025 to 0.190) | 0.057 (−0.073 to 0.171) |
| | Validation | −0.0072 (−0.0133 to −0.0013) | −0.271 (−0.459 to −0.085) | −0.188 (−0.316 to −0.060) | −0.082 (−0.227 to 0.052) |
| F1b vs F0 | Development | 0.0170 (0.0035–0.0301) | 0.197 (0.033–0.361) | 0.108 (0.000 to 0.215) | 0.089 (−0.033 to 0.211) |
| | Validation | 0.0302 (0.0149–0.0453) | 0.393 (0.217–0.584) | 0.043 (−0.085 to 0.179) | 0.351 (0.216–0.474) |
| F1c vs F0 | Development | 0.0647 (0.0447–0.0840) | 0.560 (0.399–0.721) | 0.259 (0.152–0.354) | 0.301 (0.179–0.415) |
| | Validation | 0.0615 (0.0399–0.0841) | 0.441 (0.260–0.626) | 0.060 (−0.068 to 0.197) | 0.381 (0.257–0.505) |
| F1c vs F1b | Development | 0.0476 (0.0341–0.0609) | 0.474 (0.308–0.631) | 0.278 (0.171–0.380) | 0.195 (0.073–0.317) |
| | Validation | 0.0313 (0.0158–0.0465) | 0.354 (0.163–0.544) | 0.034 (−0.094 to 0.162) | 0.320 (0.186–0.454) |
| **Elastic-net** | | | | | |
| F1a vs F0 | Development | 0.0028 (−0.0033 to 0.0085) | 0.160 (−0.007 to 0.322) | 0.095 (−0.013 to 0.209) | 0.065 (−0.057 to 0.187) |
| | Validation | 0.0052 (−0.0012 to 0.0119) | 0.085 (−0.116 to 0.285) | −0.060 (−0.188 to 0.077) | 0.144 (0.000–0.278) |
| F1b vs F0 | Development | 0.0340 (0.0192–0.0482) | 0.360 (0.197–0.518) | 0.165 (0.063–0.272) | 0.195 (0.073–0.309) |
| | Validation | 0.0274 (0.0108–0.0436) | 0.304 (0.115–0.494) | 0.026 (−0.103 to 0.162) | 0.278 (0.144–0.402) |
| F1c vs F0 | Development | 0.0722 (0.0526–0.0913) | 0.549 (0.386–0.708) | 0.241 (0.133–0.342) | 0.309 (0.187–0.423) |
| | Validation | 0.0622 (0.0414–0.0844) | 0.503 (0.327–0.692) | 0.060 (−0.077 to 0.188) | 0.443 (0.319–0.567) |
| F1c vs F1b | Development | 0.0382 (0.0251–0.0507) | 0.532 (0.367–0.689) | 0.329 (0.222–0.430) | 0.203 (0.081–0.325) |
| | Validation | 0.0348 (0.0199–0.0494) | 0.391 (0.205–0.575) | 0.051 (−0.077 to 0.179) | 0.340 (0.206–0.485) |
| **XGBoost** | | | | | |
| F1a vs F0 | Development | 0.0087 (−0.0010 to 0.0187) | −0.030 (−0.194 to 0.138) | 0.019 (−0.095 to 0.127) | −0.049 (−0.171 to 0.073) |
| | Validation | 0.0366 (0.0213–0.0511) | 0.498 (0.318–0.682) | 0.333 (0.214–0.453) | 0.165 (0.031–0.299) |
| F1b vs F0 | Development | 0.0426 (0.0217–0.0645) | 0.421 (0.254–0.588) | 0.177 (0.070–0.285) | 0.244 (0.122–0.366) |
| | Validation | 0.0370 (0.0144–0.0598) | 0.451 (0.270–0.627) | 0.162 (0.034–0.299) | 0.289 (0.144–0.413) |
| F1c vs F0 | Development | 0.0483 (0.0275–0.0702) | 0.367 (0.209–0.529) | 0.139 (0.038–0.241) | 0.228 (0.114–0.350) |
| | Validation | 0.0506 (0.0297–0.0717) | 0.516 (0.331–0.694) | 0.197 (0.077–0.325) | 0.320 (0.175–0.454) |
| F1c vs F1b | Development | 0.0057 (−0.0019 to 0.0136) | 0.156 (−0.002 to 0.318) | 0.310 (0.209–0.418) | −0.154 (−0.285 to −0.033) |
| | Validation | 0.0136 (0.0024–0.0249) | 0.121 (−0.067 to 0.315) | 0.162 (0.034–0.291) | −0.041 (−0.186 to 0.103) |

(b) Categorical NRI at a threshold of 0.50, logistic regression

| Comparison | Cohort | Categorical NRI (95% CI) | With outcome (95% CI) | Without outcome (95% CI) |
| --- | --- | --- | --- | --- |
| F1a vs F0 | Development | −0.027 (−0.064 to 0.006) | −0.019 (−0.044 to 0.006) | −0.008 (−0.033 to 0.016) |
| | Validation | 0.011 (−0.029 to 0.051) | −0.004 (−0.030 to 0.021) | 0.015 (−0.015 to 0.046) |
| F1b vs F0 | Development | 0.019 (−0.041 to 0.078) | 0.003 (−0.035 to 0.044) | 0.016 (−0.028 to 0.061) |
| | Validation | 0.060 (−0.007 to 0.127) | 0.009 (−0.030 to 0.047) | 0.052 (0.000–0.108) |
| F1c vs F0 | Development | 0.040 (−0.026 to 0.109) | −0.013 (−0.054 to 0.032) | 0.053 (0.004–0.102) |
| | Validation | 0.120 (0.042–0.197) | −0.030 (−0.081 to 0.017) | 0.149 (0.088–0.216) |
| F1c vs F1b | Development | 0.021 (−0.028 to 0.071) | −0.016 (−0.044 to 0.013) | 0.037 (0.000–0.077) |
| | Validation | 0.059 (−0.002 to 0.125) | −0.038 (−0.073 to −0.004) | 0.098 (0.046–0.149) |

(c) Reclassification of logistic regression F1c versus F0 at a threshold of 0.50

| Cohort | Outcome status | n | Low → low | Low → high | High → low | High → high |
| --- | --- | --- | --- | --- | --- | --- |
| Development | With outcome | 316 | 50 | 20 | 24 | 222 |
| | Without outcome | 246 | 128 | 13 | 26 | 79 |
| Validation | With outcome | 234 | 51 | 13 | 20 | 150 |
| | Without outcome | 194 | 101 | 8 | 37 | 48 |

IDI and NRI compare the extended with the reference model in the same participants. They were computed after validation scoring from the archived predictions and were not prespecified; the conclusions of the study rest on the prespecified ΔAUC (Supplementary Table S4). Each NRI is the sum of a component among participants with the outcome (proportion moved up minus proportion moved down) and a component among participants without the outcome (proportion moved down minus proportion moved up). In (b) and (c), predicted risk was classified as high (≥0.50) or low (<0.50); in (c), the first category refers to F0 and the second to F1c. 95% CIs from the same 2000 outcome-stratified paired bootstrap resamples used for ΔAUC (seed 20260913). No adjustment for multiplicity. IDI=integrated discrimination improvement; NRI=net reclassification improvement.

### Supplementary Table S10. DXA fat distribution by sex and outcome status (post hoc)

| Cohort, sex and measure | Without outcome mean (SD) | With outcome mean (SD) | SMD |
| --- | --- | --- | --- |
| **Development, all participants (n=562; with outcome 316, 56.2%)** | | | |
| Body fat, % | 34.2 (8.9) | 34.9 (7.9) | 0.08 |
| VAT mass, g | 486 (240) | 736 (290) | 0.94 |
| Abdominal subcutaneous fat mass, g | 1596 (793) | 1867 (807) | 0.34 |
| Gynoid fat mass, g | 4592 (1894) | 4865 (1976) | 0.14 |
| VAT to abdominal subcutaneous fat ratio | 0.35 (0.18) | 0.44 (0.19) | 0.50 |
| VAT to total abdominal fat ratio | 0.25 (0.09) | 0.30 (0.09) | 0.52 |
| Android-to-gynoid fat ratio | 0.96 (0.17) | 1.11 (0.19) | 0.82 |
| **Development, men (n=263; with outcome 168, 63.9%)** | | | |
| Body fat, % | 25.8 (6.5) | 29.1 (5.3) | 0.57 |
| VAT mass, g | 498 (242) | 750 (288) | 0.95 |
| Abdominal subcutaneous fat mass, g | 1138 (689) | 1520 (686) | 0.56 |
| Gynoid fat mass, g | 3452 (1664) | 4087 (1566) | 0.39 |
| VAT to abdominal subcutaneous fat ratio | 0.51 (0.17) | 0.54 (0.18) | 0.18 |
| VAT to total abdominal fat ratio | 0.33 (0.08) | 0.34 (0.08) | 0.18 |
| Android-to-gynoid fat ratio | 1.07 (0.17) | 1.22 (0.16) | 0.88 |
| **Development, women (n=299; with outcome 148, 49.5%)** | | | |
| Body fat, % | 39.6 (5.3) | 41.5 (4.6) | 0.38 |
| VAT mass, g | 478 (240) | 720 (292) | 0.91 |
| Abdominal subcutaneous fat mass, g | 1884 (716) | 2260 (754) | 0.51 |
| Gynoid fat mass, g | 5309 (1669) | 5748 (2025) | 0.24 |
| VAT to abdominal subcutaneous fat ratio | 0.25 (0.09) | 0.33 (0.12) | 0.74 |
| VAT to total abdominal fat ratio | 0.20 (0.05) | 0.24 (0.07) | 0.73 |
| Android-to-gynoid fat ratio | 0.90 (0.14) | 0.99 (0.14) | 0.69 |
| **Temporal validation, all participants (n=428; with outcome 234, 54.7%)** | | | |
| Body fat, % | 32.9 (8.4) | 34.2 (7.7) | 0.16 |
| VAT mass, g | 465 (224) | 671 (261) | 0.85 |
| Abdominal subcutaneous fat mass, g | 1463 (701) | 1748 (710) | 0.40 |
| Gynoid fat mass, g | 4285 (1641) | 4567 (1728) | 0.17 |
| VAT to abdominal subcutaneous fat ratio | 0.35 (0.17) | 0.42 (0.16) | 0.39 |
| VAT to total abdominal fat ratio | 0.25 (0.09) | 0.29 (0.08) | 0.43 |
| Android-to-gynoid fat ratio | 0.98 (0.18) | 1.12 (0.21) | 0.73 |
| **Temporal validation, men (n=226; with outcome 132, 58.4%)** | | | |
| Body fat, % | 26.7 (5.4) | 28.9 (5.0) | 0.41 |
| VAT mass, g | 494 (209) | 660 (239) | 0.74 |
| Abdominal subcutaneous fat mass, g | 1171 (543) | 1474 (589) | 0.54 |
| Gynoid fat mass, g | 3549 (1175) | 3850 (1284) | 0.24 |
| VAT to abdominal subcutaneous fat ratio | 0.46 (0.16) | 0.48 (0.17) | 0.14 |
| VAT to total abdominal fat ratio | 0.31 (0.07) | 0.32 (0.07) | 0.13 |
| Android-to-gynoid fat ratio | 1.09 (0.15) | 1.23 (0.18) | 0.87 |

| Cohort, sex and measure | Without outcome<br>mean (SD) | With outcome<br>mean (SD) | SMD |
| --- | --- | --- | --- |
| **Temporal validation, women (n=202; with outcome 102, 50.5%)** | | | |
| Body fat, % | 38.7 (6.3) | 41.1 (4.6) | 0.43 |
| VAT mass, g | 439 (235) | 686 (288) | 0.94 |
| Abdominal subcutaneous fat mass, g | 1737 (723) | 2102 (699) | 0.51 |
| Gynoid fat mass, g | 4977 (1720) | 5494 (1792) | 0.29 |
| VAT to abdominal subcutaneous fat ratio | 0.25 (0.09) | 0.33 (0.10) | 0.80 |
| VAT to total abdominal fat ratio | 0.20 (0.06) | 0.24 (0.06) | 0.81 |
| Android-to-gynoid fat ratio | 0.88 (0.15) | 0.98 (0.14) | 0.70 |

Post hoc descriptive analysis added after validation scoring; none of these measures entered any model. Abdominal subcutaneous fat: fat outside the abdominal cavity at approximately the L4–L5 interspace (DXXSATM); total abdominal fat: DXXTATM; gynoid fat: DXXGYFM; android-to-gynoid fat ratio: DXXAGRAT; VAT: DXXVFATM (Hologic APEX software). SMD compares participants with and without the outcome (with minus without) and is unadjusted. Body fat percentage and VAT mass are repeated from Supplementary Tables S1–S2 for comparison. VAT=visceral adipose tissue.

### Supplementary Table S11. Sensitivity, specificity and predictive values at a threshold of 0.50 (post hoc)

(a) Logistic regression models

| Model | Cohort | Sensitivity, % (95% CI) | Specificity, % (95% CI) | PPV, % (95% CI) | NPV, % (95% CI) | TP / FP / FN / TN |
|---|---|---|---|---|---|---|
| F0: age, sex, BMI, waist | Development | 77.8 (73.1–82.6) | 57.3 (51.2–63.4) | 70.1 (66.9–73.5) | 66.8 (61.5–72.1) | 246 / 105 / 70 / 141 |
| | Validation | 72.6 (66.7–78.2) | 56.2 (49.5–63.4) | 66.7 (62.8–70.5) | 63.0 (57.5–68.8) | 170 / 85 / 64 / 109 |
| F1a: F0 + body fat % | Development | 75.9 (71.2–80.4) | 56.5 (50.4–62.6) | 69.2 (65.9–72.5) | 64.7 (59.5–69.9) | 240 / 107 / 76 / 139 |
| | Validation | 72.2 (66.7–77.8) | 57.7 (50.5–64.9) | 67.3 (63.4–71.2) | 63.3 (57.9–68.8) | 169 / 82 / 65 / 112 |
| F1b: F0 + VAT | Development | 78.2 (73.7–82.6) | 58.9 (52.8–64.6) | 71.0 (67.8–74.4) | 67.8 (62.8–72.7) | 247 / 101 / 69 / 145 |
| | Validation | 73.5 (67.5–79.1) | 61.3 (54.6–68.0) | 69.6 (65.8–73.8) | 65.7 (60.5–71.4) | 172 / 75 / 62 / 119 |
| F1c: F0 + body fat % + VAT | Development | 76.6 (71.8–81.3) | 62.6 (56.5–68.3) | 72.5 (69.2–75.8) | 67.5 (62.6–72.5) | 242 / 92 / 74 / 154 |
| | Validation | 69.7 (63.7–76.1) | 71.1 (64.9–77.3) | 74.4 (70.3–78.8) | 66.0 (61.3–71.0) | 163 / 56 / 71 / 138 |

(b) Paired differences, extended minus reference model, in percentage points

| Comparison | Cohort | Sensitivity (95% CI) | Specificity (95% CI) | PPV (95% CI) | NPV (95% CI) |
|---|---|---|---|---|---|
| F1a vs F0 | Development | −1.9 (−4.4 to 0.6) | −0.8 (−3.3 to 1.6) | −0.9 (−2.3 to 0.4) | −2.2 (−4.9 to 0.4) |
| | Validation | −0.4 (−3.0 to 2.1) | 1.5 (−1.5 to 4.6) | 0.7 (−1.2 to 2.4) | 0.3 (−2.3 to 2.8) |
| F1b vs F0 | Development | 0.3 (−3.5 to 4.4) | 1.6 (−2.8 to 6.1) | 0.9 (−1.6 to 3.4) | 0.9 (−3.4 to 5.2) |
| | Validation | 0.9 (−3.0 to 4.7) | 5.2 (0.0 to 10.8) | 3.0 (0.0 to 6.2) | 2.7 (−1.4 to 6.8) |
| F1c vs F0 | Development | −1.3 (−5.4 to 3.2) | 5.3 (0.4–10.2) | 2.4 (−0.5 to 5.3) | 0.7 (−3.8 to 5.4) |
| | Validation | −3.0 (−8.1 to 1.7) | 14.9 (8.8–21.6) | 7.8 (3.9–11.7) | 3.0 (−1.6 to 7.5) |
| F1c vs F1b | Development | −1.6 (−4.4 to 1.3) | 3.7 (0.0 to 7.7) | 1.5 (−0.6 to 3.7) | −0.2 (−3.3 to 3.1) |
| | Validation | −3.8 (−7.3 to −0.4) | 9.8 (4.6–14.9) | 4.8 (1.5–8.3) | 0.3 (−3.1 to 3.8) |

Post hoc analysis computed after validation scoring from the archived predictions; no model was refitted. A predicted probability of 0.50 or higher was classified as positive; this threshold is the one used for the confusion matrices saved by the training code and for the categorical NRI in Supplementary Table S9, and it was not chosen from the results. Development estimates are from out-of-fold predictions (n=562; 316 with the outcome) and validation estimates from the frozen models (n=428; 234 with the outcome). 95% CIs are percentiles of the same 2000 outcome-stratified bootstrap resamples as in the main analysis; differences are paired on the same resampled participants. Predictive values depend on the outcome prevalence of the analysed samples (56.2% and 54.7%). FN=false negatives. FP=false positives. NPV=negative predictive value. PPV=positive predictive value. TN=true negatives. TP=true positives. VAT=visceral adipose tissue.

### Supplementary Table S12. Sensitivity analysis with waist-to-height ratio (post hoc)

(a) Performance

| Model (logistic regression) | Cohort | AUC (95% CI) | Brier score (95% CI) |
|---|---|---|---|
| F0: age, sex, BMI, waist | Development | 0.725 (0.682–0.767) | 0.209 (0.195–0.222) |
| | Validation | 0.702 (0.651–0.750) | 0.218 (0.202–0.233) |
| F0 + WHtR | Development | 0.725 (0.682–0.767) | 0.210 (0.198–0.221) |
| | Validation | 0.708 (0.659–0.757) | 0.215 (0.200–0.230) |
| F1b: F0 + VAT | Development | 0.755 (0.714–0.793) | 0.200 (0.188–0.213) |
| | Validation | 0.744 (0.696–0.791) | 0.205 (0.189–0.221) |
| F1b + WHtR | Development | 0.758 (0.716–0.797) | 0.197 (0.184–0.212) |
| | Validation | 0.746 (0.698–0.793) | 0.205 (0.189–0.221) |
| F1c: F0 + body fat % + VAT | Development | 0.768 (0.728–0.805) | 0.194 (0.179–0.209) |
| | Validation | 0.759 (0.713–0.805) | 0.202 (0.184–0.219) |
| F1c + WHtR | Development | 0.768 (0.727–0.805) | 0.194 (0.180–0.209) |
| | Validation | 0.759 (0.713–0.806) | 0.201 (0.183–0.219) |

(b) Paired increments

| Comparison | Cohort | ΔAUC (95% CI) | Brier reduction (95% CI) |
|---|---|---|---|
| F0 + WHtR vs F0 | Development | −0.0003 (−0.0091 to 0.0086) | −0.0011 (−0.0043 to 0.0023) |
| | Validation | 0.0069 (−0.0007 to 0.0147) | 0.0025 (0.0001–0.0049) |
| F1b + WHtR vs F0 + WHtR | Development | 0.0332 (0.0123–0.0537) | 0.0122 (0.0056–0.0191) |
| | Validation | 0.0371 (0.0153–0.0592) | 0.0101 (0.0036–0.0165) |
| F1c + WHtR vs F0 + WHtR | Development | 0.0431 (0.0193–0.0674) | 0.0153 (0.0072–0.0232) |
| | Validation | 0.0508 (0.0203–0.0836) | 0.0141 (0.0035–0.0248) |
| F1b vs F0 + WHtR | Development | 0.0299 (0.0090–0.0513) | 0.0096 (0.0035–0.0161) |
| | Validation | 0.0356 (0.0130–0.0584) | 0.0097 (0.0031–0.0162) |
| F1b + WHtR vs F1b | Development | 0.0032 (−0.0038 to 0.0100) | 0.0026 (−0.0006 to 0.0055) |
| | Validation | 0.0015 (−0.0009 to 0.0038) | 0.0004 (−0.0002 to 0.0009) |

Post hoc sensitivity analysis added after validation scoring. Waist-to-height ratio (WHtR) is waist circumference divided by height; its mean (SD) was 0.61 (0.10) in development and 0.59 (0.09) in validation, and its correlation with waist circumference was 0.93 in both cohorts. The three models containing WHtR were fitted in the development cohort with the same code, hyperparameter grid, outer and inner folds and seeds as the frozen logistic regression pipelines and were scored once in the validation cohort; they were not part of the 30 frozen configurations and were not used for model selection. Values for F0, F1b and F1c are those of the frozen models. ΔAUC is the extended minus the reference model; Brier reduction is the reference minus the extended model (positive values indicate improvement). 95% CIs from the same 2000 outcome-stratified paired bootstrap resamples as in the main analysis (development n=562; validation n=428). AUC=area under the receiver operating characteristic curve. VAT=visceral adipose tissue.

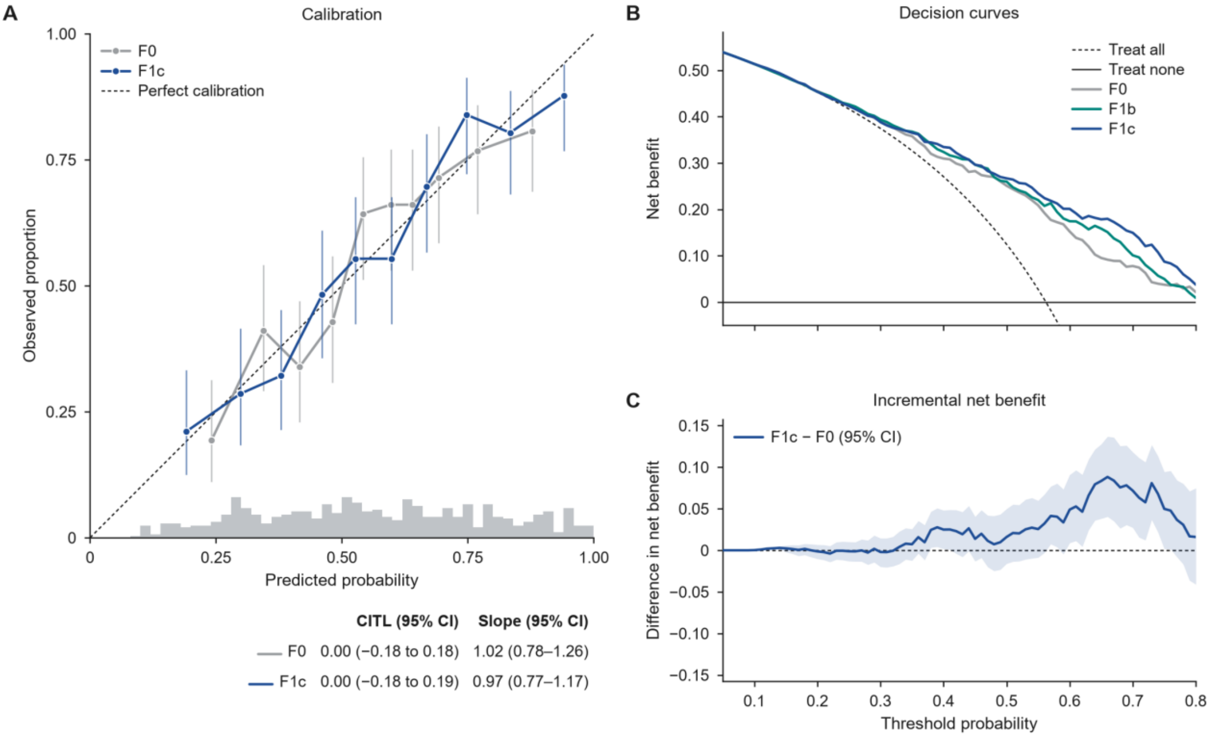



**Supplementary Fig. S1. Calibration and decision curves in the development cohort.** Out-of-fold predictions of logistic regression F0 and F1c in the development cohort (n=562); panels as in Fig. 4.

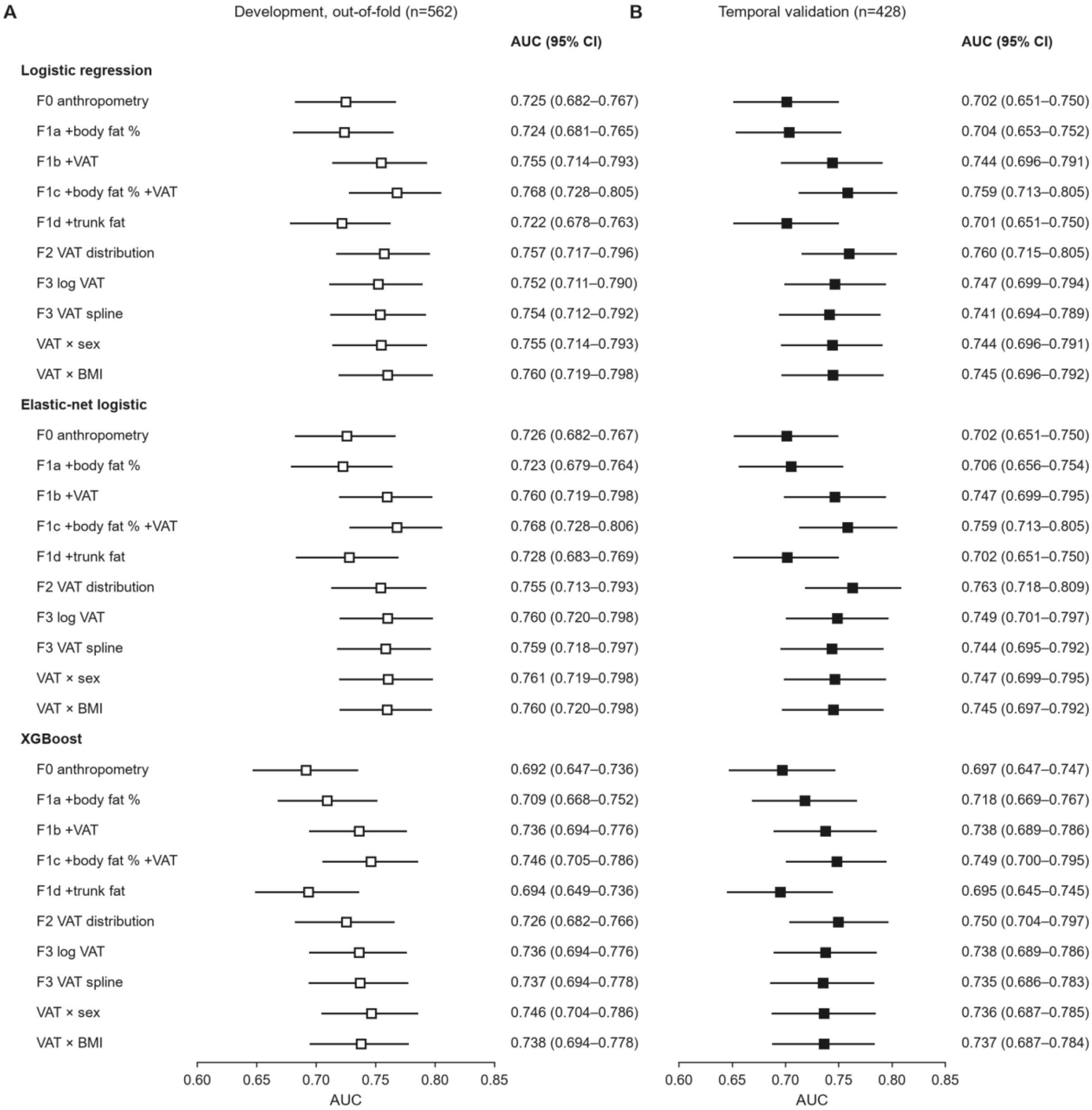



**Supplementary Fig. S2. AUC of all 30 configurations.** AUCs of the ten feature sets with three algorithms in (A) the development cohort (out-of-fold, n=562) and (B) the temporal validation cohort (n=428); lines are 95% CIs from 2000 outcome-stratified bootstrap resamples. VAT distribution: VAT residualised on BMI plus the trunk-to-total fat ratio; VAT spline: restricted cubic spline of VAT. XGBoost predictions of the log-VAT and VAT branches were identical.

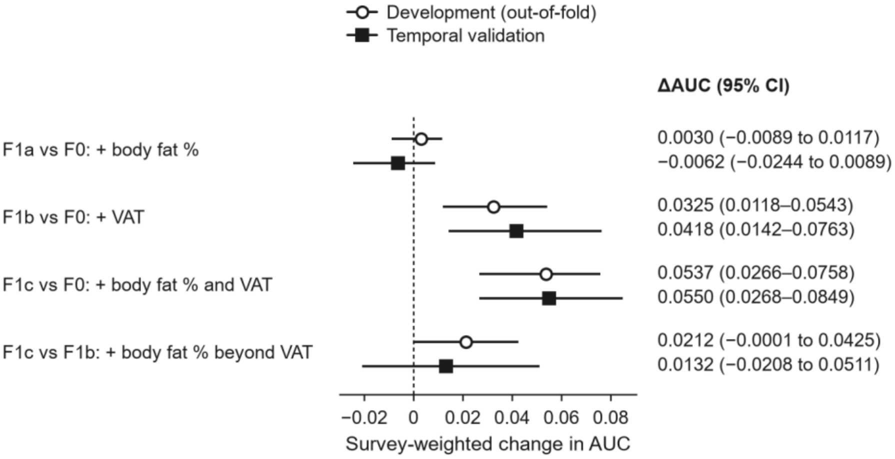


**Supplementary Fig. S3. Survey-weighted change in AUC for the four primary comparisons.** Weighted with the fasting-subsample 2-year weights; 95% CIs from a Rao–Wu rescaling bootstrap (2000 replicates) that resampled pseudo-PSUs within masked variance strata. Predictions are those of the frozen logistic regression models; no model was refitted. Symbols as in Fig. 3.

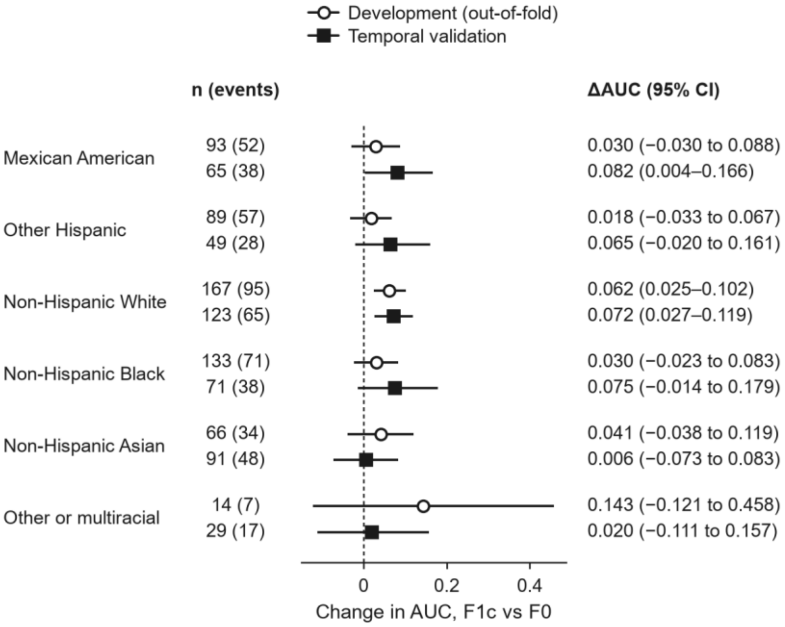


**Supplementary Fig. S4. Change in AUC by race and ethnicity.** Change in AUC of logistic regression F1c versus F0 within NHANES race and ethnicity groups, evaluated with the frozen models (no subgroup-specific fitting). Lines are 95% CIs from 2000 participant bootstrap resamples; the left column gives the number of participants (number with the outcome). No formal interaction test was performed, and differences between groups should not be inferred.
